# Age-dependent *APOE* associations with recorded response to the UK Biobank Sleep Questionnaire

**DOI:** 10.64898/2026.12.21.26371174

**Authors:** Tommi Strausz, Jesse Valliere, Satu Strausz, FinnGen, Hassan Dashti, Richa Saxena, Hanna M. Ollila

**Affiliations:** Center for Genomic Medicine, Massachusetts General Hospital, Boston, MA, USA; Broad Institute, Molecular and Population Genetics Program, 415 Main St, Cambridge, MA 02142, USA; Department of Anesthesiology, Massachusetts General Hospital, and Harvard Medical School, Boston, MA 02114, USA; Division of Sleep and Circadian Disorders, Brigham and Women’s Hospital, Harvard Medical School, Boston, MA, USA; Institute for Molecular Medicine Finland (FIMM), HiLIFE, University of Helsinki, Helsinki, Finland

## Abstract

Genetic associations in ageing cohorts may reflect who participates as well as the biology of the measured trait. A genome-wide association study of 458,626 UK Biobank participants compared 174,487 Sleep Questionnaire respondents with the remaining 284,139 participants and identified 50 genome-wide significant lead variants. *APOE* showed the strongest association (rs429358 C, β = −0.117, P = 1.19 × 10^−81^). All 56 variants with genome-wide significant SNP-by-age interactions mapped to the *APOE* region. The inverse association with rs429358 C strengthened with age (β(interaction) = −0.0130 log-odds per allele per year, P = 8.28 × 10^−59^). *APOE* ε4 carriers were underrepresented among respondents, particularly at ages 70 and older. In FinnGen, response polygenic scores derived from UK Biobank participants aged 70–84 years were associated with lower odds of registry-recorded Alzheimer’s disease and dementia. Excluding the *APOE* region markedly attenuated these associations. Genetic susceptibility to neurodegenerative disease may influence participation in questionnaire-based studies through differences in survival or the ability to respond. Such selection should be considered when interpreting genetic associations with questionnaire-derived phenotypes.

## Introduction

Large population biobanks and deeply phenotyped clinical cohorts have provided novel insight through human genetics by enabling the study of disease biology at scale^1^. These resources provide powerful opportunities to identify disease-associated loci, characterize biological pathways, and translate genetic discoveries into mechanistic therapeutic insight. However, genetic association studies are also influenced by the processes that determine who enters a study, who remains under observation, and who contributes specific phenotypic data^2–4^.

Genetic studies of UK Biobank have linked recruitment and continued participation to variation associated with education, cognition and health^5,6^. These differences matter because selecting participants on factors related to the traits under study can change estimated genetic associations^7,8^. For ageing cohorts, a central question is how the health-related genetic characteristics associated with questionnaire response change with age, particularly as neurodegenerative disease and functional decline become more relevant to continued participation.

*APOE* provides a particularly informative example of this connection between biology and participation. The ε4 allele is associated with increased Alzheimer’s disease susceptibility^9,10^ and age-dependent differences in survival^11^. Cognitive and functional decline offer a plausible pathway through which this susceptibility could reduce the ability to complete follow-up questionnaires. Previous UK Biobank work associated ε4 with lower mental-health questionnaire participation and Alzheimer’s disease genetic liability with lower participation in several optional assessments^5^. Declining ε4 frequency at older ages in another cohort also supports a contribution from mortality or severe disability^12^. These observations suggest that the same biology linking *APOE* to disease may also shape who remains available for study. More broadly, loci whose effects influence health, cognition, or longevity may become enriched or depleted in study populations in ways that alter observed association estimates.

Here, we investigate the genetic architecture of recorded response to the UK Biobank (UKB) Sleep Questionnaire, comparing respondents with the remaining analytic sample. Contributing data at follow-up requires survival to the time of assessment, access to the questionnaire and the ability and willingness to respond. We use a genome-wide association study (GWAS) across all ages, age-stratified GWASs and a SNP-by-age interaction analysis to characterize response-associated variation and its age dependence, and examine *APOE* genotype frequencies across response groups. We then test polygenic scores (PRS) derived from the UK Biobank GWASs against registry-recorded clinical outcomes in FinnGen, with and without the *APOE* region. Together, these analyses characterize how the genetic composition of optional follow-up samples varies with age and connect response-associated variation to clinically relevant disease susceptibility.

## Results

### GWAS of recorded UKB Sleep Questionnaire response shows strong polygenic signal

We used data from 458,626 European-ancestry participants to study genetic associations with recorded response to the UKB Sleep Questionnaire. We performed a genome-wide association study (GWAS) comparing 174,487 respondents with the 284,139 remaining analytic participants in the UKB, adjusting for follow-up age, sex, genotyping array, and genetic principal components. We identified 50 genome-wide significant lead variants (**Fig. 1**, **Supplementary Table S1**) suggesting a complex polygenic signal for recorded response. Several lead variants had previously reported associations with neuropsychiatric traits, including Alzheimer’s disease. The strongest response association was at the *APOE* locus (rs429358 C, P = 1.19 × 10^−81^, β = −0.117). Genomic inflation was similar in the primary pooled GWAS and the pooled analysis with expanded covariate adjustment (λ_GC_ = 1.375 and 1.351, respectively). After rescaling to 1,000 respondents and 1,000 controls, λ_1000_ was approximately 1.002 in both analyses (**Supplementary Fig. S1A, B**).

**Figure 1.**
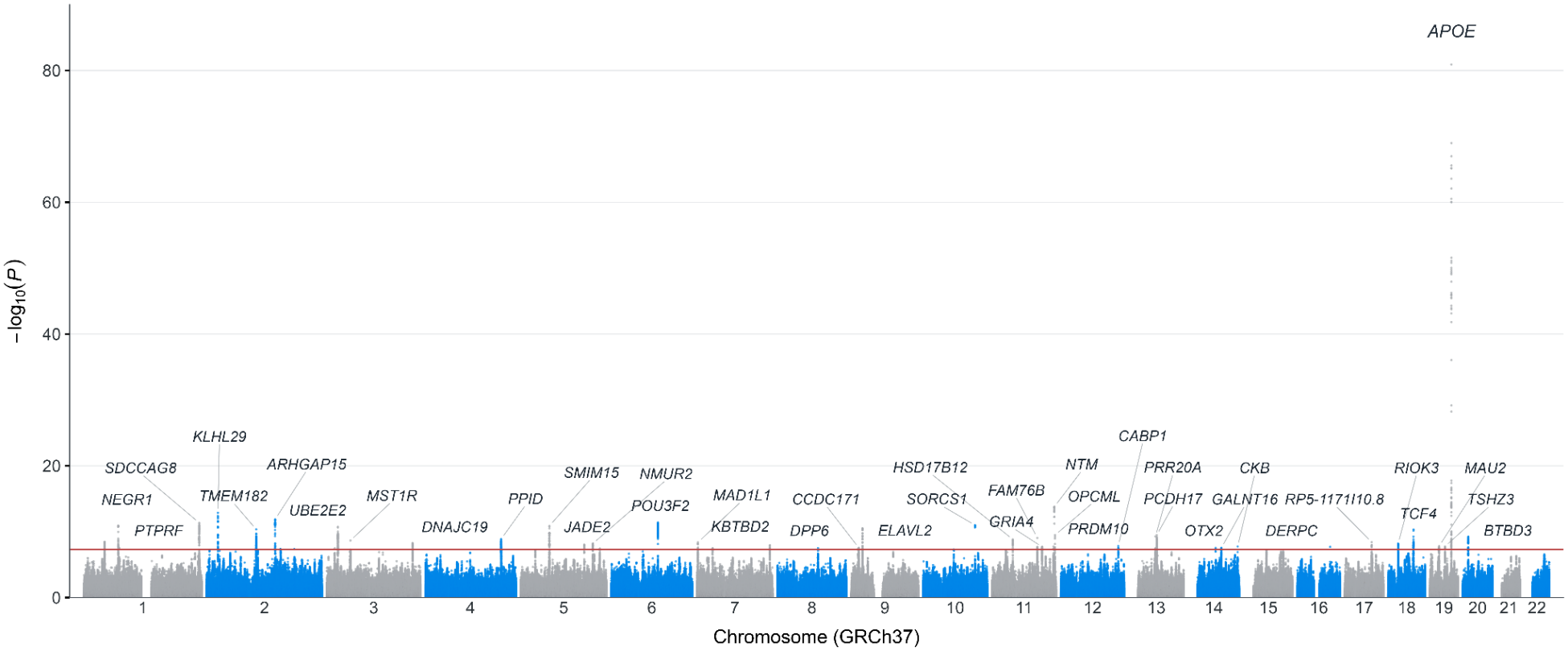
GWAS of recorded Sleep Questionnaire response identifies 50 lead variants. Genome-wide associations with recorded questionnaire response among European-ancestry participants, comparing 174,487 respondents with 284,139 remaining analytic participants. Variants are plotted by genomic position (GRCh37) and −log_10_(P). The red horizontal line indicates genome-wide significance (P = 5 × 10^−8^). The strongest association was at rs429358 in the APOE region (P = 1.19 × 10^−81^). Selected loci are labelled. Supplementary Table S1 lists all 50 lead variants.

### Non-*APOE* lead variants are associated with health and behavioural traits

Among the 49 lead variants outside *APOE*, 25 had at least one external GWAS association with a reported P < 5 × 10^−8^ (**Table 1**, **Supplementary Tables S2–S4**). The associations spanned educational attainment, cognitive traits, smoking and psychiatric phenotypes, alongside body composition, blood pressure, lipid and glycaemic traits, and blood-cell measures. Using the positional labels in **Table 1**, examples included body weight at *ELAVL2* (P = 1.0 × 10^−47^), college/university degree at *MST1R* (P = 4.0 × 10^−45^), and diastolic blood pressure at *ADO* (P = 6.3 × 10^−34^). Participation-related associations included acceptance of a mental-health questionnaire invitation at *FPGT-TNNI3K* and one of the two *TCF4* leads, and UK Biobank participation probability at *ELAVL2*.

**Table 1.**
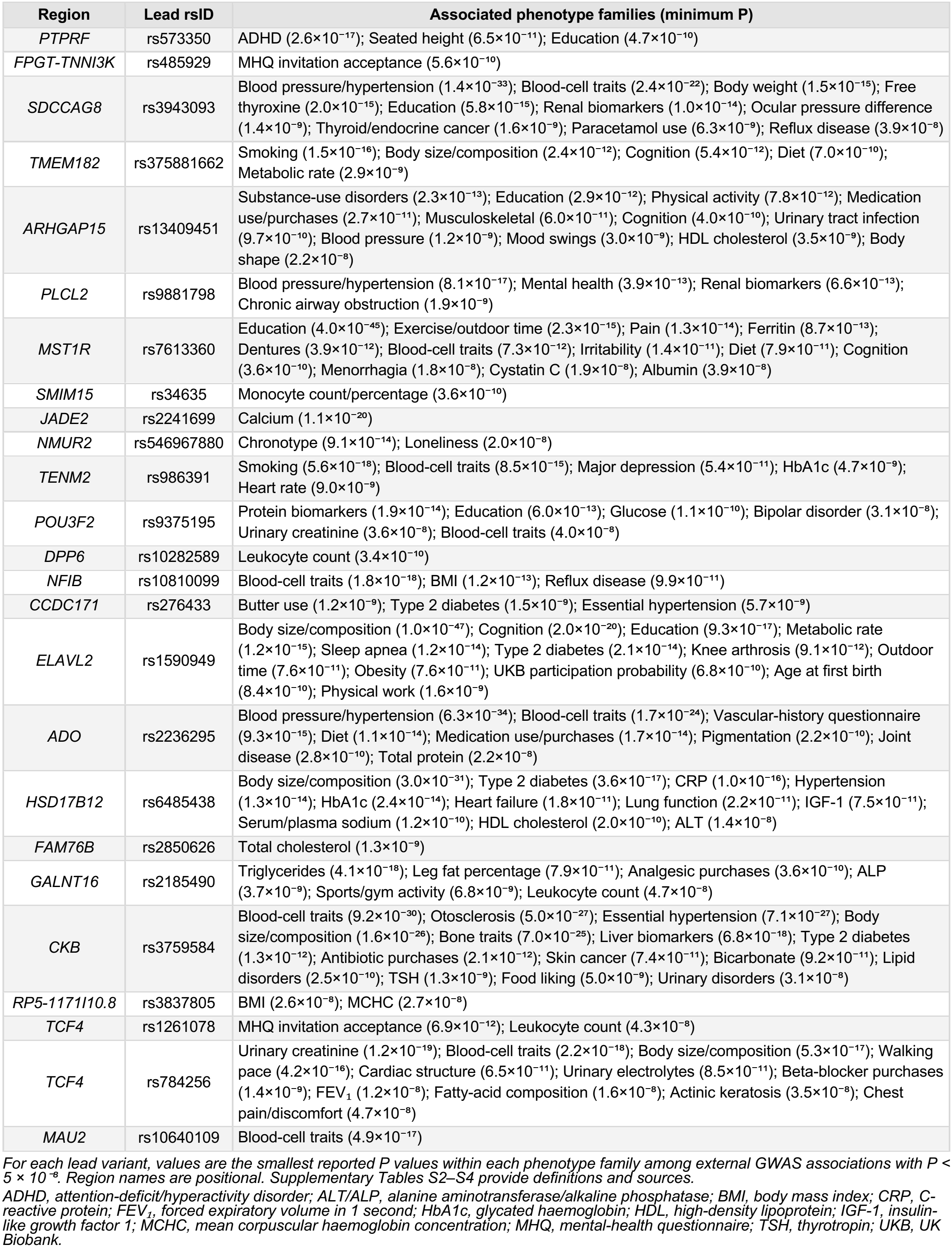
External GWAS associations of leads outside *APOE*.

### Age and sex are associated with response to the Sleep Questionnaire

Earlier UK Biobank studies reported sex differences in participation at recruitment^13^. We therefore examined how response to the optional Sleep Questionnaire varied by sex and age within the established cohort. Recorded response was more common in women than men and peaked at ages 65–69 in both sexes (**Fig. 2**). Overall, 40.5% of women and 35.1% of men had responded. Response proportions reached 50.4% and 42.6%, respectively, at ages 65–69, then declined across older age groups to 15.1% and 14.4% at ages 85 and older. Women had higher response proportions in every age group, although the difference between sexes narrowed at older ages (**Fig. 2**).

**Figure 2.**
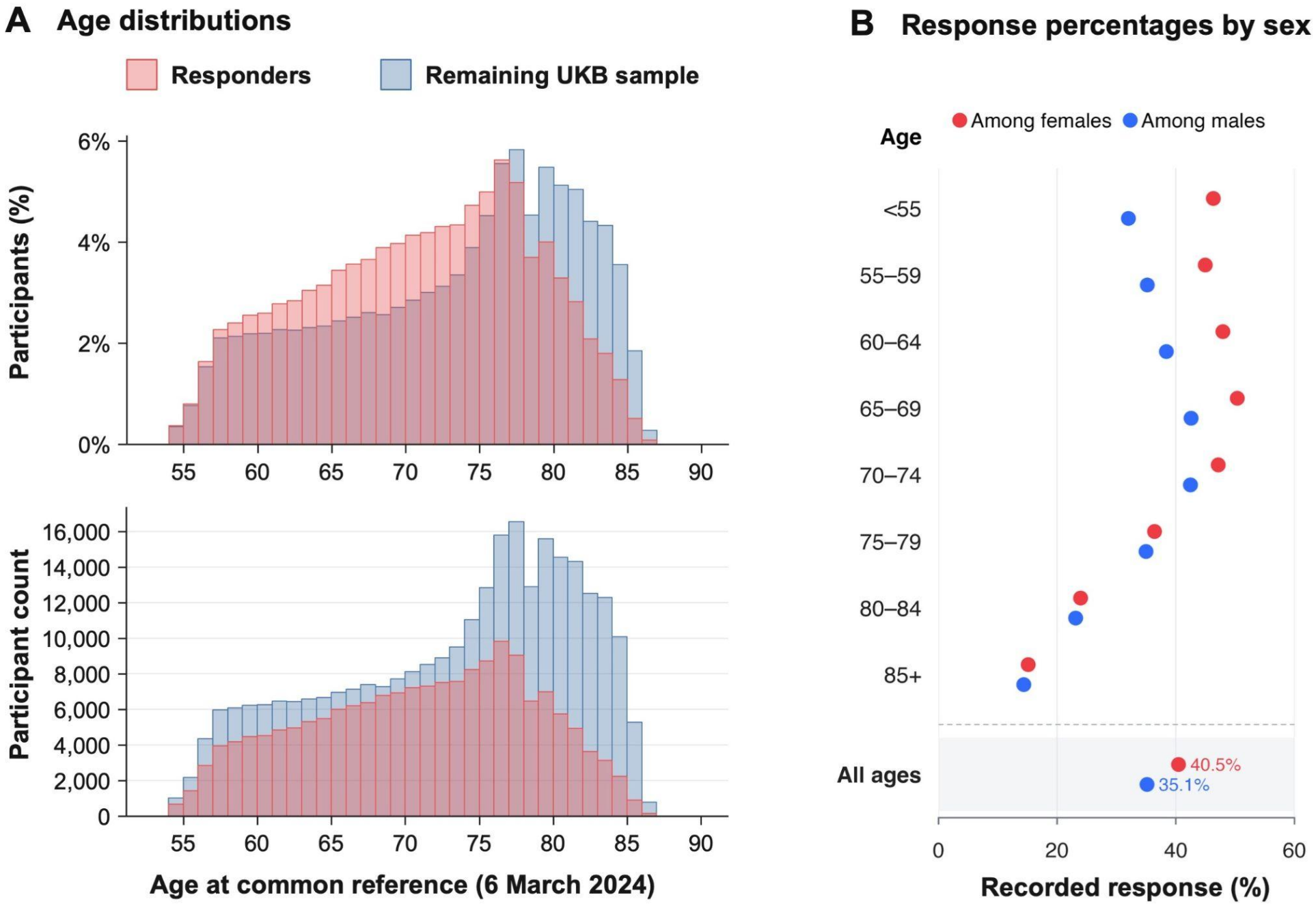
Age distributions and recorded Sleep Questionnaire response by sex. (A) Age distributions of respondents (red) and remaining analytic participants (blue), shown as percentages within each response group (top) and participant counts (bottom). Each percentage distribution sums to 100%. The distribution of respondents is shifted toward the late 60s and mid-70s, whereas the remaining analytic sample includes a larger proportion of older participants. (B) Percentage with recorded response, calculated separately within each age–sex group. Females were more likely to respond in every age group, with smaller absolute differences at older ages. All ages uses the pooled denominator for each sex. Estimates are unadjusted and use the same descriptive cohort (174,349 respondents and 284,087 remaining participants). Age is referenced to 6 March 2024.

### *APOE* ε4 carriers were underrepresented among older respondents

The lead variant rs429358 (Cys130Arg) and rs7412 (Arg176Cys) together define the three common *APOE* haplotypes (ε2, ε3 and ε4), which encode distinct isoforms of apolipoprotein E^12^. Among these three common haplotypes, the rs429358 C allele marks ε4, which represents the strongest common genetic risk factor for Alzheimer’s disease^14^.

Among 9,358,326 SNP-by-age interaction tests, 56 variants reached genome-wide significance (P < 5 × 10^−8^). All mapped to the *APOE* region on chromosome 19 (45–46 Mb, GRCh37, **Fig. 3A**). The association between the ε4-defining rs429358 C allele and lower questionnaire response strengthened with age (β(interaction) = −0.0130 log-odds per allele per year, P = 8.28 × 10^−59^, **Fig. 3A**). Consistent with this result, ε4-carrier frequencies differed little between respondents and the remaining analytic sample at ages 55–69, but carriers became increasingly underrepresented among respondents across older age groups (**Fig. 3B**). At ages 80–84, ε4 carriers and ε4/ε4 individuals were 19.9% and 53.1% less frequent among respondents, respectively. This pattern was evident in both sexes and accompanied by increasing ε3/ε3 enrichment. ε2-carrier differences were smaller and less consistent across age.

**Figure 3.**
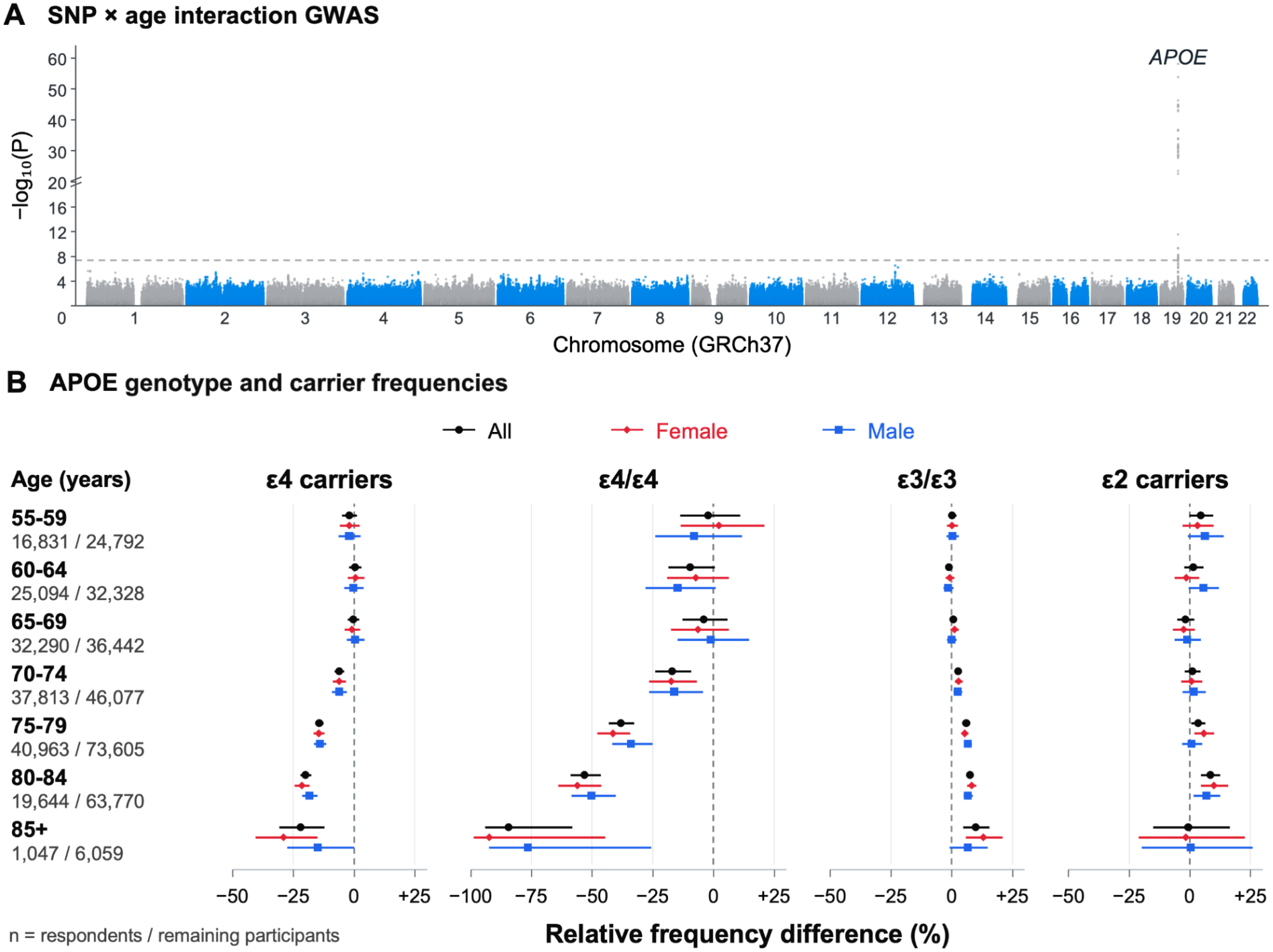
Age-dependent APOE associations with Sleep Questionnaire response. (A) SNP-by-age interaction analysis (N = 458,436), showing −log_10_(P) by genomic position (GRCh37). The dashed line marks P = 5 × 10^−8^. Vertical spacing above −log_10_(P) = 20 is compressed. (B) Unadjusted relative frequency differences for the indicated APOE groups among participants aged ≥55 (N = 456,755): 100 × (frequency in respondents/frequency in remaining participants − 1). Points show both sexes combined (black), women (red) and men (blue). Bars indicate pointwise 95% Katz/log-Wald confidence intervals. The dashed zero line denotes equal frequencies. Counts below age labels give combined-sex respondent/remaining denominators.

### Stronger ε4-defining variant associations at older ages

Age-stratified GWASs showed stronger associations between the ε4-defining rs429358 C allele and lower odds of questionnaire response in older age groups (**Fig. 4**, **Supplementary Fig. S2**). Each additional C allele was associated with 9% lower response odds at ages 70–74 (OR 0.913, 95% CI 0.888–0.938) and 26% lower odds at ages 80–84 (OR 0.738, 95% CI 0.713–0.764). Under the additive model, the estimate at ages 80–84 implied 45% lower response odds for C/C compared with T/T (OR 0.545, 95% CI 0.509–0.583). In the three age groups spanning 55–69 years, estimated reductions in response odds were 1–3% per C allele, and none of these associations was statistically significant (all P ≥ 0.177). Participants aged 85 years or older had the largest estimated reduction in response odds, although this estimate was less precise than those in the younger groups.

**Figure 4.**
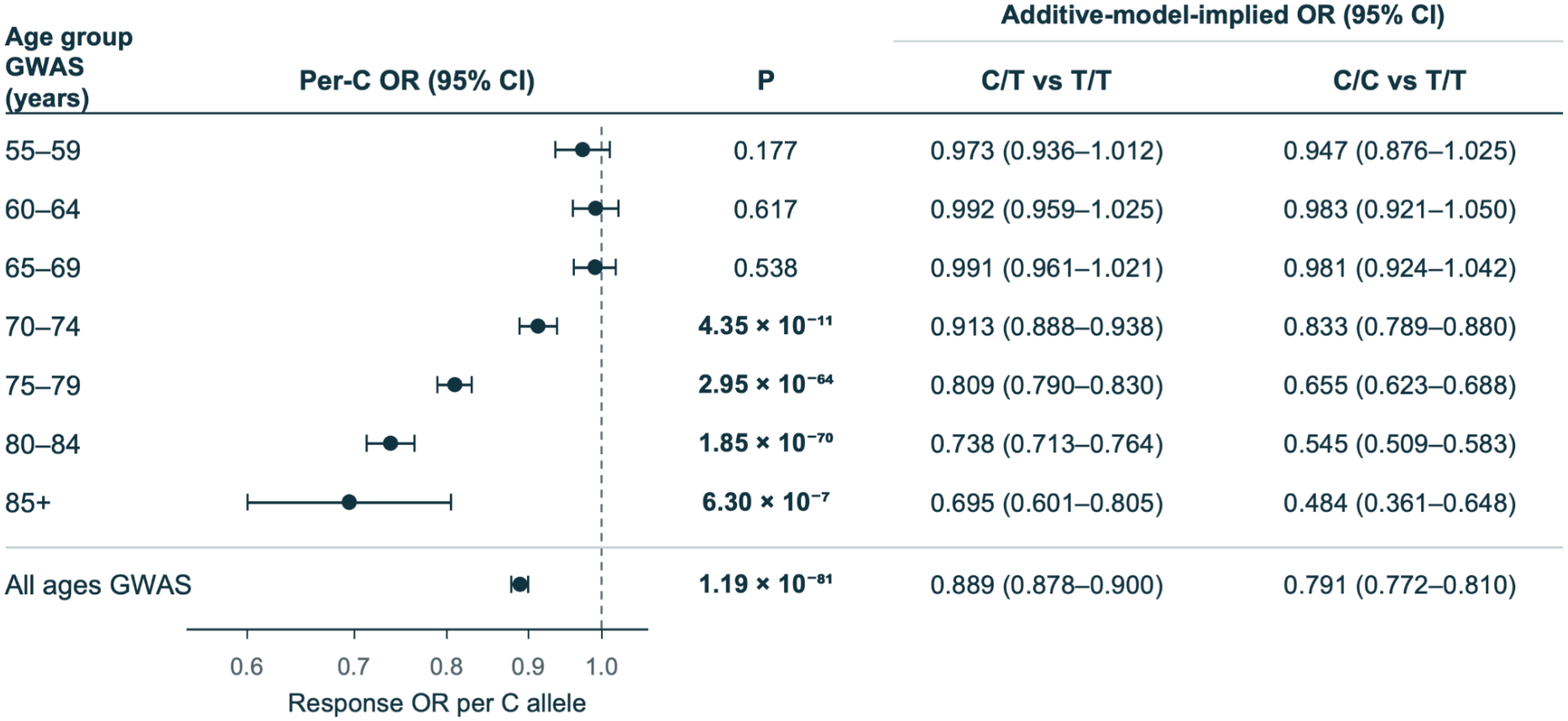
Age-stratified associations of rs429358 with UK Biobank Sleep Questionnaire response. Points show odds ratios (ORs) per additional ε4-defining rs429358 C allele from the seven age-stratified GWASs and the primary pooled GWAS (“All ages GWAS”, Fig. 1). Horizontal bars indicate 95% confidence intervals (CIs). The OR axis is logarithmic, and the dashed line marks OR = 1. Values below 1 indicate lower odds of recorded questionnaire response. Respondents were compared with the remaining analytic sample. Age was calculated at the common reference date of 6 March 2024. The per-allele OR equals 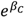, where β_C_ is the log-odds coefficient for each additional C allele. The adjacent columns show additive-model-implied C/T-versus-T/T and C/C-versus-T/T contrasts, with Ors 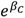 and 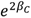, respectively. Their 95% CIs are 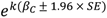, where SE is the standard error of β_C_ and k is 1 or 2. These contrasts derive from the same additive coefficient and were not fitted separately. P values are those reported by the corresponding additive GWAS association tests.

### *APOE* associations persist under flexible age adjustment

Flexible age adjustment better described the relationship between age and recorded questionnaire response while leaving the age-constant rs429358 estimate largely unchanged (**Fig. 5A–C**, **Supplementary Table S6A, Supplementary Box 2**). Quadratic and spline age functions more closely captured the observed rise and subsequent decline in response with age than linear age adjustment. Across these specifications, the per-C-allele OR remained approximately 0.89 in models assuming an age-constant genetic association (**Supplementary Table S6A**).

**Figure 5.**
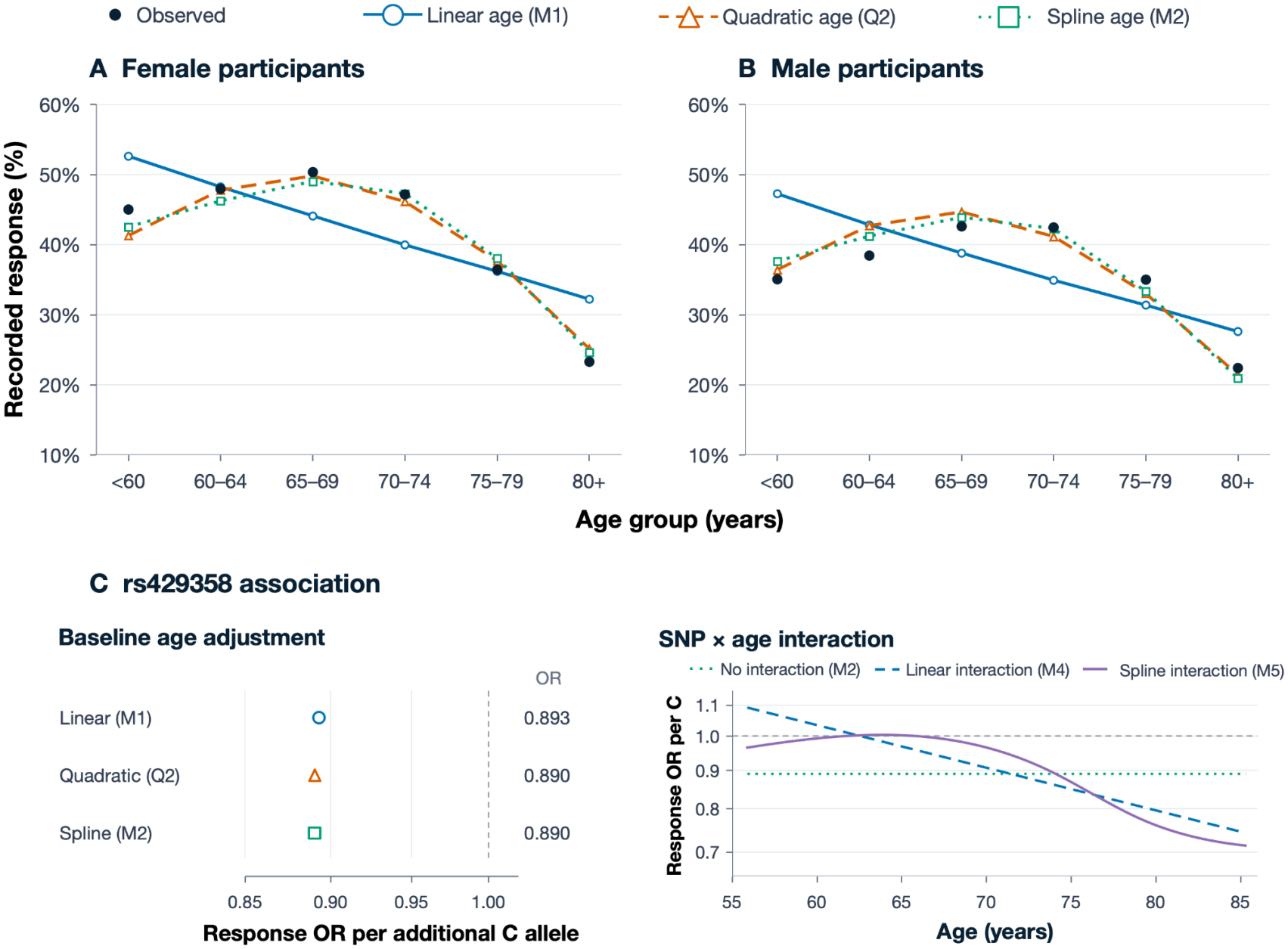
Age adjustment and rs429358 associations with UK Biobank Sleep Questionnaire response. (A, B) Observed response percentages (filled circles) and means of individual fitted probabilities (open symbols) within female (A) and male (B) age groups. Lines connect the fitted summaries. Percentages use all analytic participants within each group as the denominator. Models use linear (M1), quadratic (Q2) or four-degree-of-freedom natural cubic spline (M2) baseline age terms, without SNP-by-age interaction. (C, left) Corresponding age-constant conditional odds ratios (ORs) per additional rs429358 C allele. (C, right) ORs under the same spline baseline specification, with an age-constant (M2), linear (M4) or spline (M5) genetic log-OR function. 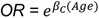, where β_C_(Age) is the modelled per-allele log-odds contrast at the specified age. Each model was fitted separately in the same 458,436 participants, comparing recorded respondents with the remaining analytic sample and adjusting for sex, genotyping array, assessment centre and 20 genetic principal components. Within each model, both sexes shared the baseline age function and genetic OR, with a sex-specific intercept. Models used each participant’s numerical age on 6 March 2024. Age groups were used only to summarize observed and fitted responses in panels A and B. Panel C (right) spans the 1st–99th age percentiles (55.89–85.31 years), without restricting model fitting. OR axes are logarithmic, with reference lines at 1. These are in-sample point estimates without confidence intervals.

With matching linear and quadratic age terms, REGENIE and conventional logistic regression (Q3) yielded nearly identical SNP-by-age interaction estimates (−0.01297 and −0.01299 log-odds per C allele per year, respectively). The interaction remained negative with linear (M3) and spline (M4) adjustment for baseline age (**Supplementary Table S6B**).

A single age-constant OR did not capture the stronger association with lower response at older ages. The spline interaction model (M5) estimated per-C-allele ORs of 0.993 at age 60 and 0.760 at age 80 (**Fig. 5C, right**). The latter corresponds to 24% lower recorded-response odds per additional C allele at age 80. Nonlinear variation in the rs429358 association with age was also evident in models that allowed the baseline age–response relationship to differ by sex (nominal P = 3.56 × 10^−13^, **Supplementary Table S5**).

The older-age association was present in both female and male participants. We found no clear evidence of sex differences in how the rs429358 association varied with age (nominal P = 0.442, **Supplementary Table S5**, **Supplementary Fig. S3**).

### Response polygenic scores are associated with clinical outcomes in FinnGen

The response polygenic score derived from the GWAS including all ages was associated with 512 of 2,835 primary clinical endpoints in FinnGen (Bonferroni-adjusted P < 0.05). Most associations were inverse (485 endpoints), meaning that higher scores were associated with lower odds of the endpoint. These inverse associations included dementia, obesity and recorded death, whereas positive associations (27 endpoints) included basal cell carcinoma and Lyme disease.

*APOE*-region exclusion most strongly attenuated associations with dementia, neurodegeneration and related medication use. Among the 512 associations identified in the primary analysis, eight decreased by at least 50% in standardized coefficient magnitude. Reductions were 60.6% for dementia, 67.2% for Alzheimer’s disease and 69.7% for anticholinesterase use (**Fig. 6D, A and G**, respectively). The reduction for other anti-dementia drug use was 68.9%. All eight remained inverse after exclusion. Inverse associations with obesity, substance-use disorders and recorded death also persisted.

**Figure 6.**
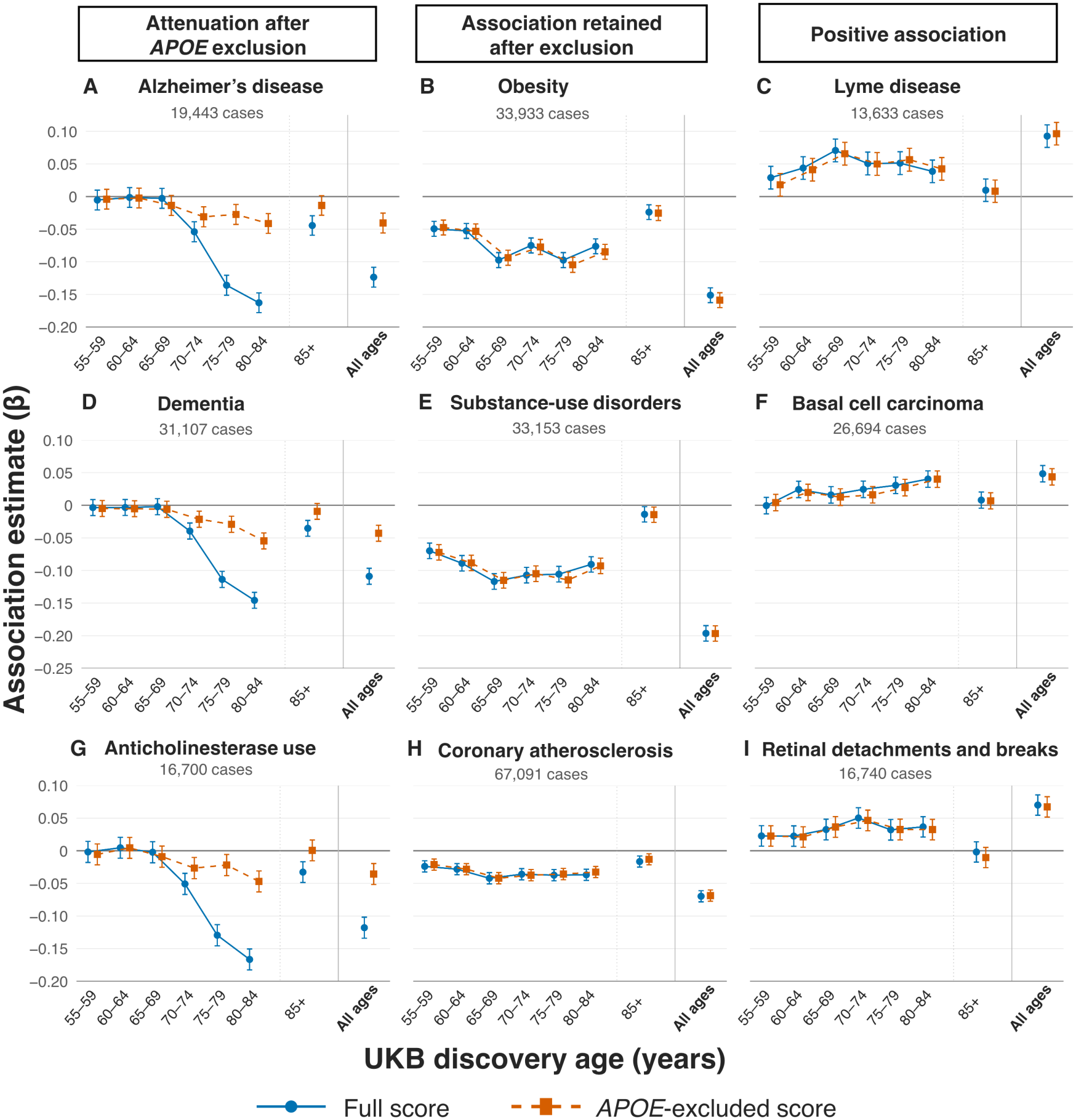
FinnGen associations of Sleep Questionnaire response polygenic scores before and after APOE-region exclusion. Positive β indicates higher FinnGen endpoint odds with a higher UK Biobank Sleep Questionnaire response score. Negative β indicates lower odds. Panels show Alzheimer’s disease (A), obesity (B), Lyme disease (C), dementia (D), substance-use disorders (E), basal cell carcinoma (F), anticholinesterase use (G), coronary atherosclerosis (H), and retinal detachments and breaks (I). Points show association coefficients per SD of each respective score for full response PRSs (blue circles, solid lines) and APOE-excluded scores (orange squares, dashed lines), with nominal 95% confidence intervals. FinnGen R13 included 500,186 participants. Endpoint case counts appear above each panel. Age groups refer to UK Biobank discovery participants, with age calculated at 6 March 2024. Lines connect estimates from the 55–84-year discovery groups. The 85+ score is shown separately because its discovery GWAS had a smaller sample. “All ages” denotes the score derived from the primary pooled GWAS (Fig. 1).

Scores derived from older UK Biobank age groups showed a more pronounced dementia-related pattern. Associations with Alzheimer’s disease, dementia and anticholinesterase use were near zero in the three five-year discovery groups spanning ages 55–69 and became progressively more negative across the 70–74, 75–79 and 80–84 groups. *APOE*-region exclusion substantially weakened these older-score associations. For Alzheimer’s disease, the 80–84 coefficient changed from −0.163 to −0.041. The 85+ score showed weaker associations with these outcomes and was derived from a smaller discovery sample. Obesity, substance-use disorders and recorded death remained inversely associated with each of the six 55–84 scores after *APOE*-region exclusion.

## Discussion

Our findings show age-dependent differences in the genetic composition of the UK Biobank Sleep Questionnaire sample and connect response-associated variation to clinical outcomes in FinnGen. The *APOE* ε4-defining allele was more strongly associated with lower response at older ages, and ε4 carriers, particularly homozygotes, were increasingly underrepresented among respondents. In FinnGen, inverse dementia-related associations were particularly pronounced for scores derived from UK Biobank groups aged 70–84 and weakened substantially after *APOE*-region exclusion. Together, these findings suggest that susceptibility to neurodegenerative disease may shape who contributes questionnaire data through differences in survival or the ability to respond. **Supplementary Box 1** summarizes the research questions, analyses and key findings.

Cognitive and functional decline offer a plausible route from *APOE*-associated susceptibility to reduced questionnaire completion. Earlier UK Biobank analyses linked ε4 to lower mental-health questionnaire participation and Alzheimer’s disease genetic liability to lower participation in several optional assessments^5^. In cognitively normal adults, ε4 carriage was associated with accelerated memory decline beginning before age 60, with suggestive evidence of an allele-dose effect^15^. Human imaging and biomarker evidence also links ε4 to blood–brain barrier dysfunction, with a marker of vascular injury predicting subsequent cognitive decline in carriers^16^. Early cognitive changes could therefore precede more pronounced limitations in questionnaire completion later in life.

The association of *APOE* with recorded response was stronger at older ages. The genetic age pattern persisted when the baseline age-response relationship was modelled more flexibly, including allowing baseline age functions to differ by sex. This makes inadequate linear age adjustment a less plausible explanation for the finding. Reduced survival offers another plausible explanation. Previous studies have associated ε4 with increased mortality^17^. Differential survival could therefore contribute to the underrepresentation of ε4 carriers among respondents.

These findings have a direct implication for the design of sleep-trait association studies. For phenotypes assessed through an optional questionnaire, cases and controls should ordinarily be drawn from respondents assessed using comparable criteria, with controls meeting an explicit phenotype-negative definition. Comparing questionnaire-derived cases with participants outside that assessment can mix genetic differences in disease status with genetic differences in response. Nonresponse should therefore not be treated as evidence that a participant does not have the sleep phenotype. Selecting cases and controls from the same assessment population addresses this particular mismatch in ascertainment.

Questionnaire-based studies can identify established disease genetics. The European restless legs syndrome (RLS) meta-analysis reported by Akçimen et al. recovered established loci, including *MEIS1* and *BTBD9*. In its UK Biobank component, rs429358-C was associated with lower questionnaire participation (OR 0.89, 95% CI 0.88–0.90), alongside an inverse association with questionnaire-defined RLS. The authors interpreted the latter cautiously, considering participation, survival and ascertainment as possible explanations^18^. This illustrates the coexistence of recognizable disease genetics and genetically selective participation although it does not establish how much selection contributes to the *APOE*-RLS association.

Analyses restricted to respondents still require trait-specific evaluation. Genotype-related differences in response alone do not necessarily distort an association within that sample. However, if *APOE*-related health and other determinants of the sleep phenotype both influence response, conditioning on response can induce a non-causal association between *APOE* and the sleep phenotype (**Fig. 7**)^19^. This may be particularly relevant when health-seeking behaviour influences both participation and the reporting or diagnosis of the phenotype. An *APOE* association in such an analysis could reflect biological effects, selection, or both. The direction and magnitude of any distortion therefore need to be evaluated for the particular phenotype and sampling design.

**Figure 7.**
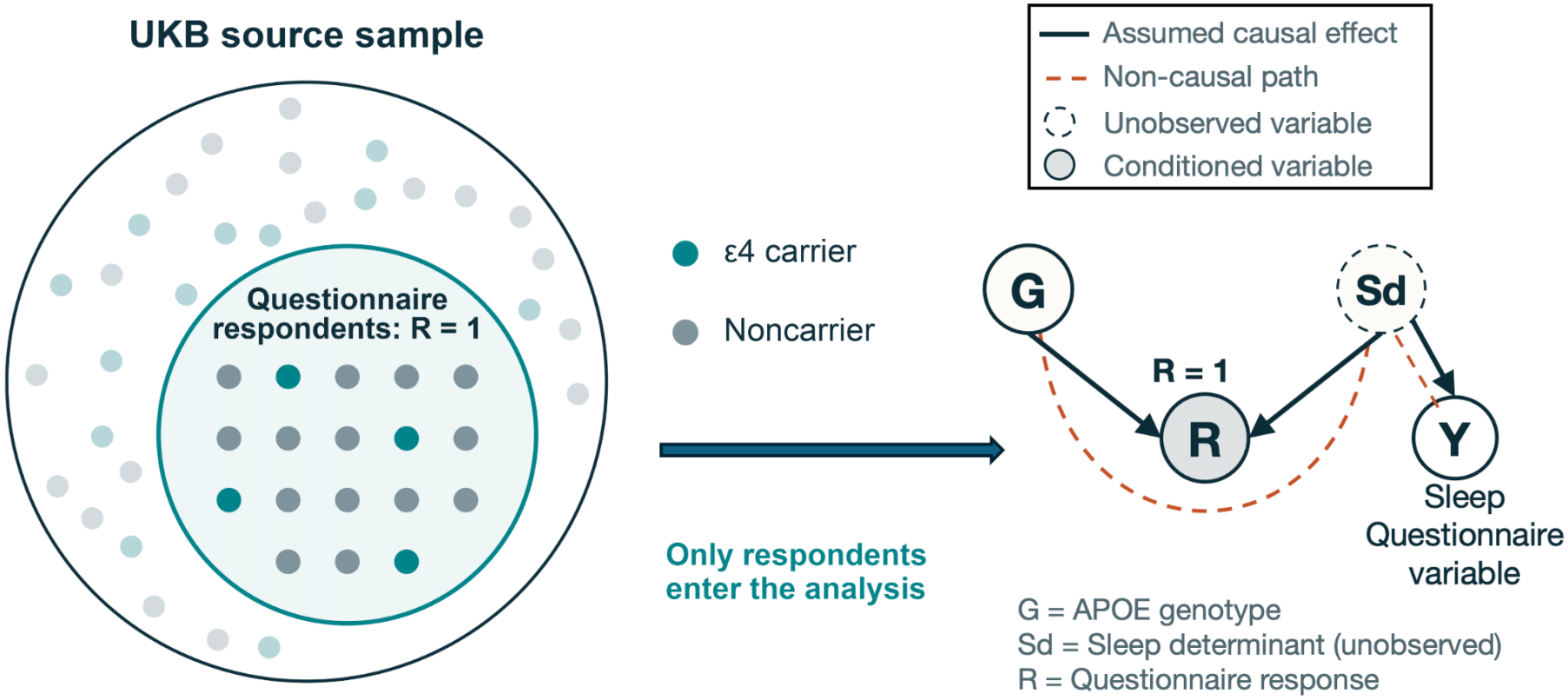
Selection: conditioning on questionnaire response. The participant schematic illustrates the underrepresentation of APOE ε4 carriers within the respondent subset. The diagram concerns a sleep-trait GWAS restricted to respondents. In our GWAS, recorded response was itself the outcome. In the causal diagram, G denotes APOE genotype, R recorded questionnaire response, Sd an unobserved determinant of sleep, and Y a questionnaire-derived sleep trait. Solid arrows represent assumed causal relationships, the dashed circle marks an unobserved variable, and shading indicates conditioning on R = 1. Under this model, restricting analysis to respondents opens the non-causal path G → R ← Sd → Y, indicated in orange. The G → R arrow can represent effects mediated through health or survival. A biological effect of G on Y could coexist with this pathway but is omitted for clarity. The diagram illustrates a possible bias mechanism^19^. The graphical representation of collider conditioning was adapted from Neal (2020)^20^, with permission.

The response definition in this study limits our ability to distinguish the processes underlying the observed associations. Our comparison group comprised all other participants in the analytic sample, including those who may have died before the questionnaire became available. We lacked individual dates of death and could not confirm who had been invited. Lower recorded response could therefore reflect reduced survival or opportunity for follow-up, as well as differences in the ability or willingness to complete the questionnaire (**Extended Data Fig. 1**). The cross-sectional age comparisons introduce a related limitation, as older and younger participants represent different groups, with different histories of survival and participation. The stronger *APOE* association at older ages therefore does not establish how an individual carrier’s probability of response changes over time.

Inverse probability weighting has been used to reduce bias from selective recruitment into UK Biobank^8,21,22^. These weights account for differences in the probability of joining UK Biobank but do not directly address subsequent response to the optional Sleep Questionnaire.

The FinnGen PRS findings also require care when interpreting differences between scores. Because the age-specific PRSs were estimated in different discovery groups, differences in their clinical associations may reflect the precision of the discovery estimates and the performance of the resulting scores, as well as differences in the genetic associations with response. Similarly, attenuation of standardized associations after *APOE*-region exclusion indicates that variants in this region contribute to the observed PRS associations, but does not identify the pathway connecting genotype, health and participation. In particular, attenuation of dementia-related associations does not establish that dementia actually mediated the association with questionnaire response.

These findings suggest a focused approach to evaluating selection in future sleep studies. The *APOE* results motivate attention to age and cognitive or functional health, while the broader response PRS associations identify additional health domains that could warrant examination. For a particular sleep phenotype, these profiles could help prioritize a limited set of relevant measures available before questionnaire administration and guide sensitivity analyses of case–control ascertainment. Candidate measures should have plausible connections to both response and the phenotype under study. As biobanks age, explicit ascertainment and targeted evaluation of participation will help researchers assess whether response-related differences materially affect the genetic associations they seek to estimate.

## Methods

### Study populations and ethics

We investigated recorded response to the optional UK Biobank Sleep Questionnaire and examined its genetic correlates using clinical endpoints in FinnGen^23^ release R13.

UK Biobank piloted the online Sleep Questionnaire in December 2022 and began the main phase in late January 2023. Participants could access the questionnaire via an email invitation or directly through the participant website^24^. Invitations were sent between 6 December 2022 and 6 March 2024 (UK Biobank Data-Field 32135). We identified respondents by matching participants to the respondent list compiled for the UK Biobank Sleep Questionnaire project. All other participants included in each analysis formed the comparison group. Individual dates of death and invitation were unavailable for this comparison, and therefore we could not establish which members of the comparison group had an opportunity to respond. The primary pooled GWAS used a cohort selected for European ancestry.

We used 6 March 2024, the date of the last recorded questionnaire invitation, as the common reference date. Follow-up age was calculated from birth month and year, assuming birth on the fifteenth of the month and dividing the number of days from birth to the reference date by 365.25. This reference-date age was used for the follow-up-age GWASs and descriptive analyses. It represents the age each participant would have reached on that date, irrespective of survival or the timing of any response.

### UK Biobank ethics statement

The North West Multi-centre Research Ethics Committee approved UK Biobank as a research tissue bank. All participants provided written informed consent at enrolment for the use of their data and samples in health-related research. We used UK Biobank data under application 6818.

### FinnGen ethics statement

Study subjects in FinnGen provided informed consent for biobank research, based on the Finnish Biobank Act. Alternatively, separate research cohorts, collected prior the Finnish Biobank Act came into effect (in September 2013) and start of FinnGen (August 2017), were collected based on study-specific consents and later transferred to the Finnish biobanks after approval by Fimea (Finnish Medicines Agency), the National Supervisory Authority for Welfare and Health. Recruitment protocols followed the biobank protocols approved by Fimea. The Coordinating Ethics Committee of the Hospital District of Helsinki and Uusimaa (HUS) statement number for the FinnGen study is Nr HUS/990/2017.

The FinnGen study is approved by Finnish Institute for Health and Welfare (permit numbers: THL/2031/6.02.00/2017, THL/1101/5.05.00/2017, THL/341/6.02.00/2018, THL/2222/6.02.00/2018, THL/283/6.02.00/2019, THL/1721/5.05.00/2019 and THL/1524/5.05.00/2020), Digital and population data service agency (permit numbers: VRK43431/2017-3, VRK/6909/2018-3, VRK/4415/2019-3), the Social Insurance Institution (permit numbers: KELA 58/522/2017, KELA 131/522/2018, KELA 70/522/2019, KELA 98/522/2019, KELA 134/522/2019, KELA 138/522/2019, KELA 2/522/2020, KELA 16/522/2020), Findata permit numbers THL/2364/14.02/2020, THL/4055/14.06.00/2020, THL/3433/14.06.00/2020, THL/4432/14.06/2020, THL/5189/14.06/2020, THL/5894/14.06.00/2020, THL/6619/14.06.00/2020, THL/209/14.06.00/2021, THL/688/14.06.00/2021, THL/1284/14.06.00/2021, THL/1965/14.06.00/2021, THL/5546/14.02.00/2020, THL/2658/14.06.00/2021, THL/4235/14.06.00/2021, THL/4990/14.02.00/2023 Statistics Finland (permit numbers: TK-53-1041-17 and TK/143/07.03.00/2020 (earlier TK-53-90-20) TK/1735/07.03.00/2021, TK/3112/07.03.00/2021) and Finnish Registry for Kidney Diseases permission/extract from the meeting minutes on 4th July 2019.

The Biobank Access Decisions for FinnGen samples and data utilized in FinnGen Data Freeze 13 include: THL Biobank BB2017_55, BB2017_111, BB2018_19, BB_2018_34, BB_2018_67, BB2018_71, BB2019_7, BB2019_8, BB2019_26, BB2020_1, BB2021_65, BB22-0025-A01, BB22-0025-A03, BB23-0222-A01, BB22-0025-A04, BB22-0025-A06, BB22-0025-A08, THLBB2024_30. Finnish Red Cross Blood Service Biobank 7.12.2017, 13.11.2023, 001-2023, Helsinki Biobank HUS/359/2017, HUS/248/2020, HUS/430/2021 §28, §29, HUS/150/2022 §12, §13, §14, §15, §16, §17, §18, §23, §58, §59, HUS/128/2023 §18, BB22-0025-A01, BB22-0025-A02, BB22-0025-A05, BB22-0025-A07, BB22-0025-A09, BB22-0025-A10, BB22-0025-A03, BB23-0222-A01, BB22-0025-A04, BB22-0025-A06, BB22-0025-A08, Amendment_BB22-0025-A05, Decision allowing to continue data processing until 31st Aug 2027: BB_2021-0140, HUS/150/2022 §12, BB_2021-0139, HUS/150/2022 §13, BB_2021-0161,HUS/150/2022 §14, BB_2021-0164, HUS/150/2022 §15, BB_2021-0169, HUS/150/2022 §16, BB_2021-0170, HUS/150/2022 §17, BB_2021-0179, HUS/150/2022 §18, BB_2022-0262, HUS/150/2022 §58, BB22-0067, HUS/150/2022 §59, Auria Biobank AB17-5154 and amendment #1 (August 17 2020) and amendments BB_2021-0140, BB_2021-0156 (August 26 2021, Feb 2 2022), BB_2021-0169, BB_2021-0179, BB_2021-0161, AB20-5926 and amendment #1 (April 23 2020) and it’s modifications (Sep 22 2021), BB_2022-0262, BB_2022-0256, BB22-0025-A01, BB22-0025-A02, BB22-0025-A03, BB23-0222_A01, BB22-0025-A02, BB22-0025-A05, BB22-0025-A07, BB22-0025-A09, BB22-0025-A10, BB22-0025-A03, BB23-0222-A01, BB22-0025-A04, BB22-0025-A06, BB22-0025-A08, Decision allowing to continue data processing until 31st Aug 2027: AB20-5926, BB_2021-0140, BB_2021-0156, BB_2021-0161, BB_2021-0161, BB_2021-0164, BB_2021-0169, BB_2021-0179, BB_2022-0262, Biobank Borealis of Northern Finland_2017_1013, 2021_5010, 2021_5010 Amendment, 2021_5018, 2021_5018 Amendment, 2021_5015, 2021_5015 Amendment, 2021_5015 Amendment_2, 2021_5023, 2021_5023 Amendment, 2021_5023 Amendment_2, 2021_5017, 2021_5017 Amendment, 2022_6001, 2022_6001 Amendment, 2022_6006 Amendment, 2022_6006 Amendment_2, BB22-0067, 2022_0262, 2022_0262 Amendment, BB22-0025-A01, BB22-0025-A02, BB22-0025-A05, BB22-0025-A07, BB22-0025-A09, BB22-0025-A10, BB22-0025-A03, BB23-0222-A01, BB22-0025-A04, BB22-0025-A06, BB22-0025-A08, Decision allowing to continue data processing until 31st Aug 2027: BB/2021/5015, BB/2021/5017, BB/2021/5018, BB/2021/5023, BB/2022/6006, BB/2022/6001, BB/2022-0262, BB/2021/5010, Biobank of Eastern Finland 1186/2018 and amendment 22§/2020, 53§/2021, 13§/2022, 14§/2022, 15§/2022, 27§/2022, 28§/2022, 29§/2022, 33§/2022, 35§/2022, 36§/2022, 37§/2022, 39§/2022, 7§/2023, 32§/2023, 33§/2023, 34§/2023, 35§/2023, 36§/2023, 37§/2023, 38§/2023, 39§/2023, 40§/2023, 41§/2023, BB22-0025-A01, BB22-0025-A02, BB22-0025-A05, BB22-0025-A07, BB22-0025-A09, BB22-0025-A10, BB22-0025-A03, BB23-0222-A01, BB22-0025-A04, BB22-0025-A06, BB22-0025-A08, Decision allowing to continue data processing until 31st Aug 2027: MO-BB_2021-0179-A0, MO-BB_2021-0156_PRE-A01, BB_2021-0140, MO-BB_2021-0170_PRE-A0, MO-BB_2021-0169-A01, MO-BB_2022-0256-A01, MO-BB_2021-0161-A01, MO-BB_2021-0161-A02, BB22-0067-A01, MO-BB_2022-0262-A0, Finnish Clinical Biobank Tampere MH0004 and amendments (21.02.2020 & 06.10.2020), BB2021-0140 8§/2021, 9§/2021, §9/2022, §10/2022, §12/2022, 13§/2022, §20/2022, §21/2022, §22/2022, §23/2022, 28§/2022, 29§/2022, 30§/2022, 31§/2022, 32§/2022, 38§/2022, 40§/2022, 42§/2022, 1§/2023, BB2021-0140, BB22-0025-A01, BB_2021-0161, BB22-0025-A02, BB22-0025-A05, BB22-0025-A07, BB22-0025-A09, BB22-0025-A10, BB22-0025-A03, BB23-0222-A01, BB22-0025-A04, BB22-0025-A06, BB22-0025-A08, Decision allowing to continue data processing until 31st Aug 2027: BB_2021-0140, BB_2021-0161, BB_ 2021-0179, BB_ 2021-0156, BB_ 2021-0169, BB_ 2021-0170, BB22-0067-A01, Central Finland Biobank 1-2017, BB_2021-0169, BB_2021-0179, BB_2022-0256, BB_2022-0262, Decision allowing to continue data processing until 31st Aug 2027 for projects: BB_2021-0179, BB22-0067,BB_2022-0262, BB_2021-0170, BB_2021-0164, BB_2021-0161, and BB_2021-0169, BB22-0025-A01, BB22-0025-A02, BB22-0025-A05, BB22-0025-A07, BB22-0025-A09, BB22-0025-A10, BB22-0025-A03, BB23-0222-A01, BB22-0025-A04, BB22-0025-A06, BB22-0025-A08, Terveystalo Biobank STB 2018001 and amendment 25th Aug 2020, Finnish Hematological Registry and Clinical Biobank decision 18th June 2021, Amendment 2nd January 2024 and Arctic biobank P0844: ARC_2021_1001, ARC_2023_3003 (BB22-0025-A01), BB22-0025-A03, BB23-0222-A01, BB22-0025-A04, BB22-0025-A06, BB22-0025-A08.

### UK Biobank genotype data and association testing

Genome-wide association analyses used REGENIE^25^ v4.0 with autosomal genomic coordinates reported in GRCh37. Step 1 used genotype calls in a PLINK BED resource comprising 435,827 variants, a block size of 1,000 and five-fold cross-validation to obtain leave-one-chromosome-out (LOCO) predictions. Step 2 tested genotype dosages in chromosome-specific PGEN files conditional on the corresponding LOCO predictions, using a minimum minor-allele count of 5 and fast approximate Firth correction for logistic tests with P < 0.05.

Of 458,936 participants of European ancestry with defined response status, 458,626 had complete covariate data and were included in the pooled GWAS (174,487 respondents and 284,139 remaining participants). Models adjusted for continuous follow-up age, sex, genotyping array and genetic principal components (PCs) 1–10.

For rs429358, we reversed the sign of the reported T-allele coefficient to express associations per C allele. Genome-wide significance was defined as P < 5 × 10^−8^. We ranked genome-wide significant variants by increasing P value and retained a variant as a lead if it was more than 400 kb from every previously selected lead on the same chromosome. After mapping the 50 lead variants to GRCh38, we queried FinnGen Anno for previously reported GWAS and molecular quantitative trait locus associations (**Supplementary Tables S1 and S2**). The GWAS resources included FinnGen^23^, cross-biobank meta-analyses and the Open Targets Platform^26^. For lead variants outside *APOE*, we grouped external GWAS associations with P < 5 × 10^−8^ by phenotype family and reported the smallest P value for each variant within each family (**Table 1**, **Supplementary Tables S3 and S4**).

### Age-stratified GWASs

Separate association analyses were conducted in seven follow-up-age groups: 55–59, 60–64, 65–69, 70–74, 75–79, 80–84 and 85 years or older. Each model included continuous age within the group, sex, genotyping array, assessment centre and 20 PCs calculated within that age group. PCs were obtained by approximate PCA^27^ after a minor-allele-frequency filter of 0.1. Each analysis used the REGENIE LOCO and association-test settings described above. We assembled the seven age groups separately from the pooled GWAS, with 484,672 participants in total (**Supplementary Table S8**). In each group, we classified participants on the respondent list used for the pooled European-ancestry GWAS as respondents and all others as controls.

### SNP-by-age interaction analysis

The interaction analysis included 458,436 participants, comprising 174,349 respondents and 284,087 remaining participants. Follow-up age was centred at its sample mean, approximately 72.39 years, before final model exclusions. Step 1 included sex, genotyping array, assessment centre and 20 PCs, without age. Step 2 included SNP dosage, centred age, centred age squared and the SNP-by-centred-age term, together with the same non-age covariates and LOCO prediction.

The SNP coefficient in the full interaction model describes its association at the centring age. The interaction coefficient describes the change in the per-allele log odds ratio per additional year of age. The ordinary conditional SNP test also included centred age and age squared but omitted the SNP-by-age term. We assessed genome-wide significance for 9,654,602 variants in the conditional SNP test and 9,358,326 variants in each of the two tests from the interaction model.

### Genomic inflation

We calculated the genomic inflation factor (λ_GC_) from the median P value for variants with minor allele frequency ≥1% in each analysis. We rescaled λ_GC_ to 1,000 respondents and 1,000 controls (λ_1000_) using the respective sample counts^28^. We repeated these calculations for the 9,654,441 variants shared by the two pooled tests without interaction, matched on chromosome, position and alleles. Both measures were unchanged at the reported precision.

### *APOE* genotype construction and descriptive analyses

A targeted *APOE* dataset was assembled using rs429358 and rs7412, extracted with PLINK^29^ v2.0.0-a.7LM (6 August 2025), counting the rs429358 C allele and rs7412 T allele. We used rounded allele counts to classify two-locus genotypes and infer diplotypes. We assigned the common ε2/ε4 configuration to phase-ambiguous double heterozygotes and flagged noncanonical combinations.

We calculated 20 PCs for the targeted dataset by approximate PCA in 459,044 genotype-matched participants selected for European ancestry, using 254,235 variants after a minor-allele-frequency filter of 0.05. Before covariate exclusions, the dataset included 458,936 participants, comprising 174,487 respondents and 284,449 remaining participants.

The analysis of response by age and sex included 458,436 participants (174,349 respondents and 284,087 remaining participants) with complete data on response, follow-up age, centred age, sex, genotyping array, assessment centre and PCs 1–20. Of these, 1,661 were younger than 55. We applied no *APOE*-specific exclusions. Sex was coded as female or male. We calculated the proportion of recorded respondents among all participants in each age–sex group. Groups were <55, 55–59, 60–64, 65–69, 70–74, 75–79, 80–84 and ≥85 years, with left-closed/right-open boundaries. The All ages proportion for each sex used pooled counts, rather than an average of group-specific proportions. The displayed proportions were unadjusted, without confidence intervals or hypothesis tests.

Age distributions in the same 458,436-person descriptive cohort were additionally displayed as one-year-bin counts and as percentages normalized separately within each response-status group. These histograms describe the age distribution conditional on response status and are distinct from the within-age response proportions.

For the *APOE* genotype-frequency comparisons, we excluded 20 participants with noncanonical genotypes and 1,661 participants younger than 55 years, leaving 456,755 participants (173,682 respondents and 283,073 remaining participants). Phase-assumed double heterozygotes were retained in the primary descriptive subset. Within age and sex strata, we calculated the ratio of genotype frequency among respondents to that in the remaining sample and expressed the relative difference as 100 × (ratio − 1). Pointwise 95% confidence limits used the Katz/log-Wald interval for the ratio^30^, transformed to the same scale. For genotype counts x_1_ and x_0_ within respondent and comparator denominators n_1_ and n_0_, respectively, the standard error of the log frequency ratio was √(1/x_1_ − 1/n_1_ + 1/x_0_ − 1/n_0_). These estimates were unadjusted within strata. The ε4-carrier, ε4/ε4, ε3/ε3 and ε2-carrier categories overlap.

### Sensitivity to age specification

We assessed whether the age-dependent association between rs429358 and UK Biobank Sleep Questionnaire response was sensitive to the form of age adjustment. We fitted logistic regression models M3, Q3 and M4 in the same 458,436 participants with complete outcomes and covariates and a valid rs429358 C-allele count. There were 174,349 recorded respondents and 284,087 remaining participants. The outcome was coded 1 for recorded response and 0 for the remaining analytic sample. Age was calculated at the common reference date of 6 March 2024 and entered as a centred continuous variable.

We modelled the baseline relationship between age and the log odds of response using a linear term (M3), a quadratic function (Q3) or a natural cubic spline with four degrees of freedom (M4). Each model included the rs429358 C-allele count and its interaction with centred age, together with sex, genotyping array, assessment centre and the first 20 genetic principal components.

We estimated coefficients separately for each model by maximum likelihood. In each model, the log odds ratio per additional C allele varied linearly with age. We compared the estimated change in this log odds ratio per year across models (**Supplementary Table S6B**). These three models had no sex-by-age or genotype-by-sex interactions.

For the M and Q models, we compared fitted probabilities and point estimates of the genetic association descriptively.

To examine an age-constant genetic association, we fitted models with linear (M1), quadratic (Q2) or four-degree-of-freedom natural cubic spline (M2) baseline age functions. M5 combined the spline baseline with a nonlinear genetic age function. The baseline age function and genetic association were shared across sexes, with a sex-specific intercept. For **Fig. 5A, B**, we compared observed response percentages with mean individual fitted probabilities from M1, Q2 and M2 in 12 age–sex groups, using each participant’s observed covariates.

The S and SX models used the same participants and allowed sex-specific baseline age functions and a genetic sex offset. They compared age-constant, shared or sex-specific linear, and shared or sex-specific nonlinear genetic age functions, using three, four (primary) and five spline degrees of freedom. Nested logistic models were compared by likelihood-ratio tests. A penalized generalized additive model provided a smoothing sensitivity check in the same participants. Across the displayed ages, we calculated nominal 95% simultaneous bands for the female and male OR curves jointly and a separate band for the female-to-male OR ratio. All sensitivity models retained relatives without adjustment for relatedness. The tests and bands therefore assume independent observations. Model restrictions and nested comparisons are reported in **Supplementary Tables S7 and S5**, respectively. **Supplementary Box 2** explains what each comparison assesses. The Supplementary Methods provide the full equations and describe how we calculated the bands.

### Polygenic score discovery and construction

We examined associations between polygenic scores (PRSs) derived from UK Biobank Sleep Questionnaire response GWASs and clinical endpoints in FinnGen R13. A higher response PRS indicates a genetic profile associated with higher odds of recorded response in UK Biobank. The primary score (“All ages”) was derived from the pooled GWAS shown in **Fig. 1**. Seven additional scores used discovery groups aged 55–59, 60–64, 65–69, 70–74, 75–79, 80–84 and ≥85 years at the common reference date of 6 March 2024.

Scores were constructed using PRS-CS^31^, with the 1000 Genomes European linkage-disequilibrium reference panel^32^, HapMap3 variants^33^ and FinnGen R13 genotype reference. Global shrinkage was estimated automatically, with a=1, b=0.5, 1,000 MCMC iterations, 500 burn-in iterations and thinning every five iterations. PRS-CS returned per-allele posterior SNP effects. Each full score was compared with a score excluding GRCh37 chromosome 19 positions 44,400,000–46,400,000 (noAPOE).

Each score was separately z-standardized using its own mean and SD across all participants with a nonmissing score in its FinnGen score file, before endpoint-specific exclusions. Scores were not restandardized within individual endpoint analyses. Association coefficients represent adjusted log odds per one reference-population SD of the respective score, and odds ratios are exp(β). Full/noAPOE comparisons therefore describe differences in standardized association magnitude, rather than a common raw-score contrast.

### FinnGen endpoint associations

FinnGen R13 included 500,186 participants^34^. For each endpoint, we estimated response PRS associations among eligible cases and controls using logistic regression with a logit link in R speedglm^35^ (maximum 50 iterations), adjusting for age, categorical sex and the first ten genetic principal components. Analyses required matching phenotype and PRS identifiers, complete and finite model variables, and at least 20 cases and 20 controls after exclusions. Full and noAPOE results were matched by endpoint and discovery-score source. Paired full and noAPOE models used matching samples and specifications.

Age was taken from the endpoint-specific follow-up-age field, representing first-event age for cases and age at follow-up termination, including death or emigration where applicable, for controls. Missing values were replaced by age at death or end of follow-up. We did not adjust for relatedness.

Of 4,402 endpoint definitions, we retained 4,352 after removing 50 that yielded identical results to their corresponding base definitions for all eight UK Biobank scores, both with and without the *APOE* region. Following exploratory review, a clinically curated primary family of 2,835 endpoints was defined to represent distinct clinical questions. A further 1,162 supporting definitions and 355 entries outside primary clinical scope were retained separately. The primary analysis used the full All ages PRS, with Bonferroni significance defined as P < 0.05/2,835 (approximately 1.764 × 10^−5^). Age-specific and noAPOE associations were secondary. All reported 95% confidence intervals are nominal.

*APOE*-region comparisons were summarized as Δβ = β(noAPOE) − β(full) and percentage change in association magnitude, 100 × [|β(noAPOE)|/|β(full)| − 1]. Negative percentage changes indicate attenuation, reported as positive percentage reductions in the Results. Absolute percentage changes below 5% were classified as minor and those of at least 50% as major attenuation or increase. These comparisons describe standardized associations rather than a causal *APOE* fraction or a formal test of coefficient differences. Age profiles refer to UK Biobank discovery groups, not age strata within FinnGen. The ≥85-year score was displayed separately because its discovery GWAS was substantially smaller.

### Use of AI-assisted tools

We used ChatGPT and Codex (OpenAI) to assist with scientific writing and language editing, evaluate and challenge methodological choices, develop and refine analysis and plotting code, check the consistency of results and help prepare the supplementary materials. We also used these tools to help arrange and annotate figures based on existing results and code-generated plots. The authors reviewed the AI-assisted work, including the code, figures and scientific interpretations, and take responsibility for the accuracy and integrity of the study.

## Supporting information

Supplementary Tables S1-S4 and FinnGen author list

## Data availability

Researchers can apply to UK Biobank for access to participant data through its Access Management System (https://ams.ukbiobank.ac.uk/). Access to Finnish individual-level genotype and health register data requires separate applications to the Finnish biobanks through Fingenious (https://site.fingenious.fi/en/) and to Findata (https://findata.fi/en/), respectively. The supplementary tables provide lead-variant results, external annotations and sample counts.

## Acknowledgements

We want to acknowledge the participants and investigators of the FinnGen study. The FinnGen project is funded by two grants from Business Finland (HUS 4685/31/2016 and UH 4386/31/2016) and the following industry partners: AbbVie Inc., Alnylam Pharmaceuticals, Inc., AstraZeneca UK Ltd, Bayer AG, Biogen MA Inc., Boehringer Ingelheim International GmbH, Bristol Myers Squibb Inc. (and Celgene Corporation & Celgene International II Sàrl), Genentech Inc., GlaxoSmithKline Intellectual Property Development Ltd., Johnson&Johnson Innovative Medicine Inc., Maze Therapeutics Inc., Merck Sharp & Dohme LLC, Novartis AG, Pfizer Inc. and Sanofi US Services Inc. Following biobanks are acknowledged for delivering biobank samples to FinnGen: Auria Biobank (https://www.auria.fi/biopankki/en/), THL Biobank (https://thl.fi/en/our-services/thl-biobank1), Helsinki Biobank (https://www.helsinginbiopankki.fi/en/front-page), Biobank Borealis of Northern Finland (https://oys.fi/en/front-page/for-researchers/biobank-borealis-of-northern-finland/), Finnish Clinical Biobank Tampere (https://www.pirha.fi/web/english/for-professionals/finnish-clinical-biobank-tampere), Biobank of Eastern Finland (https://www.ita-suomenbiopankki.fi/?lang=en), Central Finland Biobank (https://www.hyvaks.fi/sairaala-nova/biopankki), Finnish Red Cross Blood Service Biobank (https://www.veripalvelu.fi/en/biobank/). Terveystalo Biobank and Arctic Biobank (https://www.oulu.fi/en/university/faculties-and-units/faculty-medicine/northern-finland-birth-cohorts-and-arctic-biobank). All Finnish Biobanks are members of BBMRI.fi infrastructure (https://www.bbmri-eric.eu/national-nodes/finland/). Finnish Biobank Cooperative - FINBB (https://finbb.fi/) is the coordinator of BBMRI-ERIC operations in Finland. The Finnish biobank data can be accessed through the Fingenious® services (https://site.fingenious.fi/en/) managed by FINBB.

This research has been conducted using the UK Biobank Resource under application number 6818.

## Author contributions

T.S., H.M.O. and R.S. conceived the study. T.S. and H.M.O. designed the study and planned the analyses. T.S., J.V. and S.S. performed the statistical analyses. T.S. developed the analysis code, interpreted the results and prepared the figures and supplementary materials. H.D. and R.S. contributed to the interpretation of the findings. T.S. and H.M.O. drafted and revised the manuscript. All the authors critically reviewed the scientific content.

---

**Extended Data Fig. 1.**
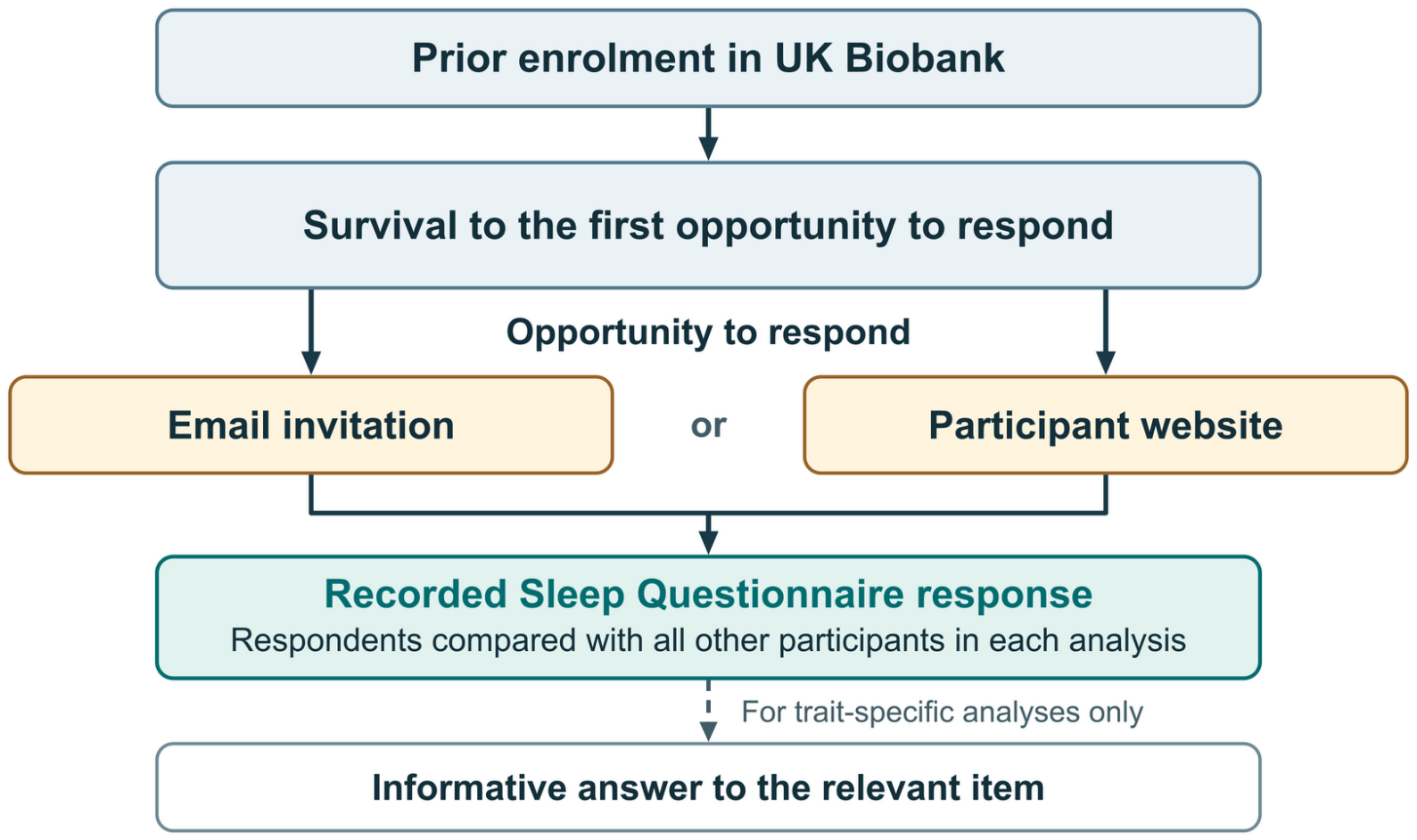
Stages shaping inclusion in the UK Biobank Sleep Questionnaire sample. Following initial recruitment into UK Biobank^13^, participants had to survive to their first opportunity to complete the Sleep Questionnaire. They could access the questionnaire via an email invitation or directly through the participant website^24^. Our GWAS compared recorded respondents with the remaining participants in each analysis. Differences in recorded response may therefore reflect survival, access to the questionnaire or completion. Analyses of individual sleep phenotypes additionally require an informative answer to the relevant questionnaire item.

