## Supplementary Information for "Age-dependent *APOE* associations with recorded response to the UK Biobank Sleep Questionnaire"




**Supplementary boxes**

| | | |
|---|---|---|
| **Box 1** | Research questions, analytical approaches and key findings | 2 |
| **Box 2** | Does the stronger rs429358 association at older ages depend on how age is modelled? | 6 |

**Supplementary figures**

| | | |
|---|---|---|
| **S1** | Quantile–quantile plots and genomic inflation across 11 GWAS tests | 3 |
| **S2** | Genome-wide associations by age group | 4 |
| **S3** | Sex-specific associations of rs429358 with questionnaire response | 5 |

**Supplementary Methods and Results**

| | | |
|---|---|---|
| **Methods** | Age adjustment, genotype-by-age interactions and sex-specific models | 7 |
| **Results** | Model fit, comparison with REGENIE and sensitivity to spline specification | 11 |

**Tables in this document**

| | | |
|---|---|---|
| **S5** | Nested comparisons of genetic age functions | 12 |
| **S6A** | Per-C-allele odds ratios in models assuming a constant association | 13 |
| **S6B** | Annual interaction estimates and ratios of odds ratios a decade apart | 13 |
| **S7** | Restrictions defining the sex-specific genetic models | 13 |
| **S8** | Respondents and remaining participants in each age-stratified GWAS | 14 |

**Separate Excel workbook**

| | |
|---|---|
| **S1** | Lead variants for recorded questionnaire response |
| **S2** | External annotations and notes on the data sources |
| **S3 and S4** | Overview and detailed associations of lead variants outside *APOE* |
| **FinnGen** | Consortium member list in the “FinnGen banner authors” worksheet |

### Supplementary Box 1. Research questions, analytical approaches and key findings

The pooled genome-wide association study (GWAS) compared 174,487 UK Biobank Sleep Questionnaire respondents with the remaining 284,139 participants. We could not establish who among the latter had an opportunity to respond (**Extended Data Fig. 1**).

| Question | Analysis | Key finding |
| --- | --- | --- |
| **Which genetic variants were associated with recorded response?** | Pooled GWAS and previously reported external GWAS associations of lead variants (**Fig. 1**, **Table 1**, **Supplementary Tables S1–S4**). | We identified 50 lead variants. The strongest association was at *APOE* (rs429358). Of 49 lead variants outside *APOE*, 25 had reported genome-wide significant associations with other traits. |
| **How did response vary by age and sex?** | Response proportions by age and sex (**Fig. 2**). | Response was more common in women in each age group and peaked at ages 65–69 in both sexes. |
| **Were ε4 carriers equally represented in the two groups?** | *APOE* genotype frequencies by age among respondents and remaining participants (**Fig. 3B**). | Carrier frequencies were similar at ages 55–69. At ages 80–84, ε4 carriers were 19.9% less frequent among respondents than among the remaining participants. |
| **Did the rs429358 association vary with age?** | SNP-by-age interaction and age-stratified GWASs (**Figs. 3A and 4**, **Supplementary Fig. S2** and **Table S8**). | The association strengthened with age (interaction $P = 8.28 \times 10^{-59}$). Each additional C allele was associated with 9% lower odds of recorded response at ages 70–74 and 26% lower odds at ages 80–84. |
| **Could age adjustment explain this pattern?** | Alternative age models (**Fig. 5**, **Supplementary Fig. S3A** and **Supplementary Box 2**). | The stronger association at older ages persisted with flexible age adjustment in both sexes. |
| **How did response polygenic scores relate to health in FinnGen?** | Clinical associations before and after excluding the *APOE* region (**Fig. 6**). | Higher scores derived from the three UK Biobank age groups spanning 70–84 years were associated with lower odds of Alzheimer’s disease and dementia. These associations weakened after *APOE*-region exclusion. |

*Age is the age participants would have reached on 6 March 2024. Samples differed across analyses. **Supplementary Table S8** gives the sample sizes for each age-stratified GWAS.*

**Implication for sleep-trait studies (Fig. 7).** Cases and controls should ordinarily come from respondents assessed using comparable criteria. A missing response cannot establish that a trait is absent. Restricting analyses to respondents can itself introduce selection bias.

### Supplementary figures

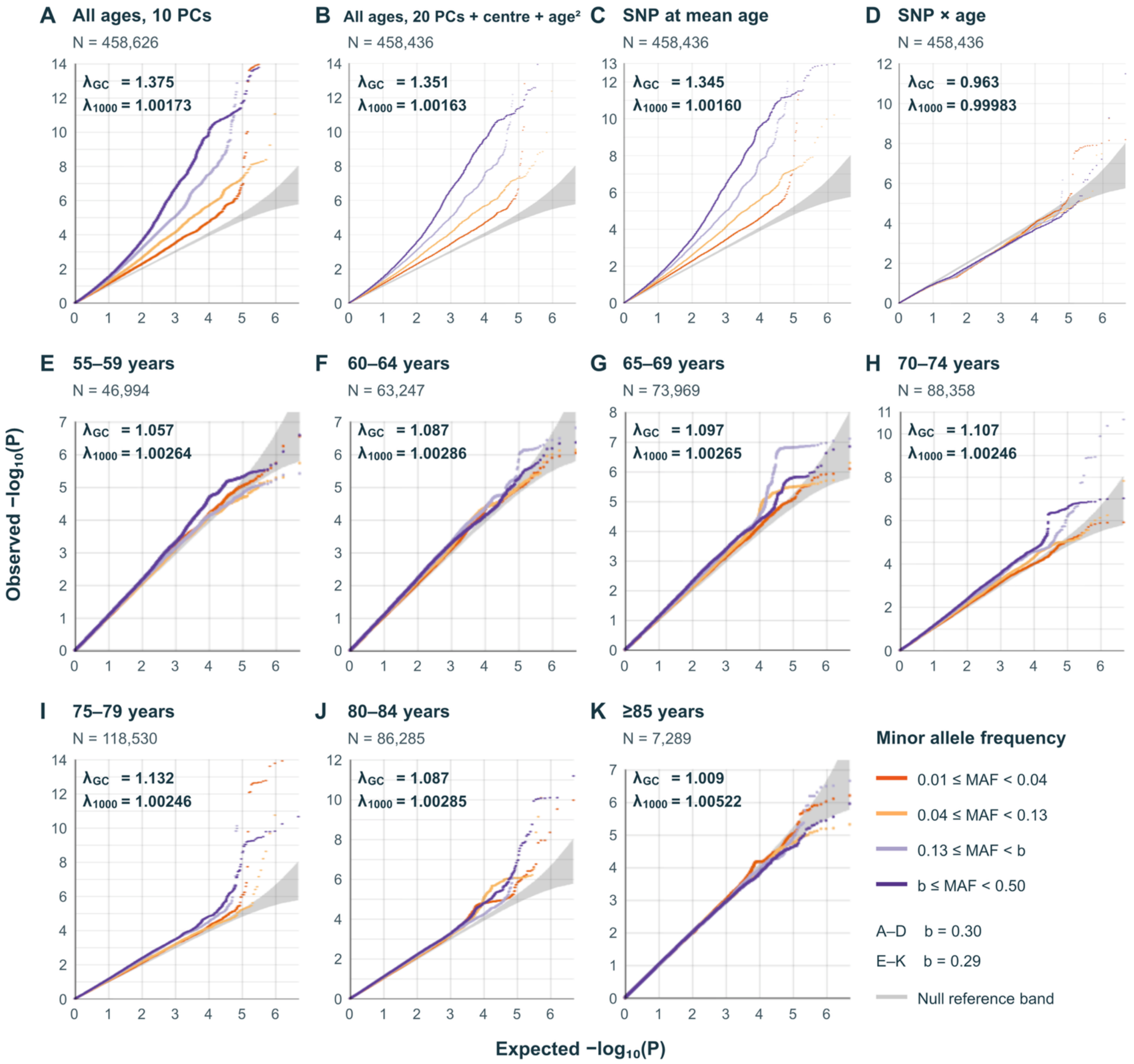



***Supplementary Figure S1. Quantile–quantile plots for recorded UK Biobank Sleep Questionnaire response.***

*Genomic inflation was similar in the primary (A) and expanded (B) pooled analyses. Both included age, sex and genotyping array. Model B used 20 recalculated genetic principal components (PCs) instead of 10 and added assessment centre and age squared. Samples and variant sets differed. Of 458,936 participants with a defined response status, 458,626 had complete covariate data for A and 458,436 for B–D.*

*The corresponding interaction model tested the SNP effect at the centring age (approximately 72.39 years, C) and the SNP-by-age interaction (D). E–K show separate GWASs by age on 6 March 2024.*

*Colours indicate minor allele frequency (MAF) groups with rounded boundaries. The most extreme associations in the APOE region, including rs429358, fall outside the displayed ranges in panels A–D, I and J. We included these variants when calculating genomic inflation. $\lambda_{GC}$ is the median-based genomic inflation factor for variants with MAF ≥ 1%. $\lambda_{1000}$ rescales $\lambda_{GC}$ to 1,000 respondents and 1,000 controls. For the interaction test (D), this rescaling is descriptive, because the statistical power to detect SNP-by-age interactions depends on the age distribution as well as the numbers of respondents and controls.*

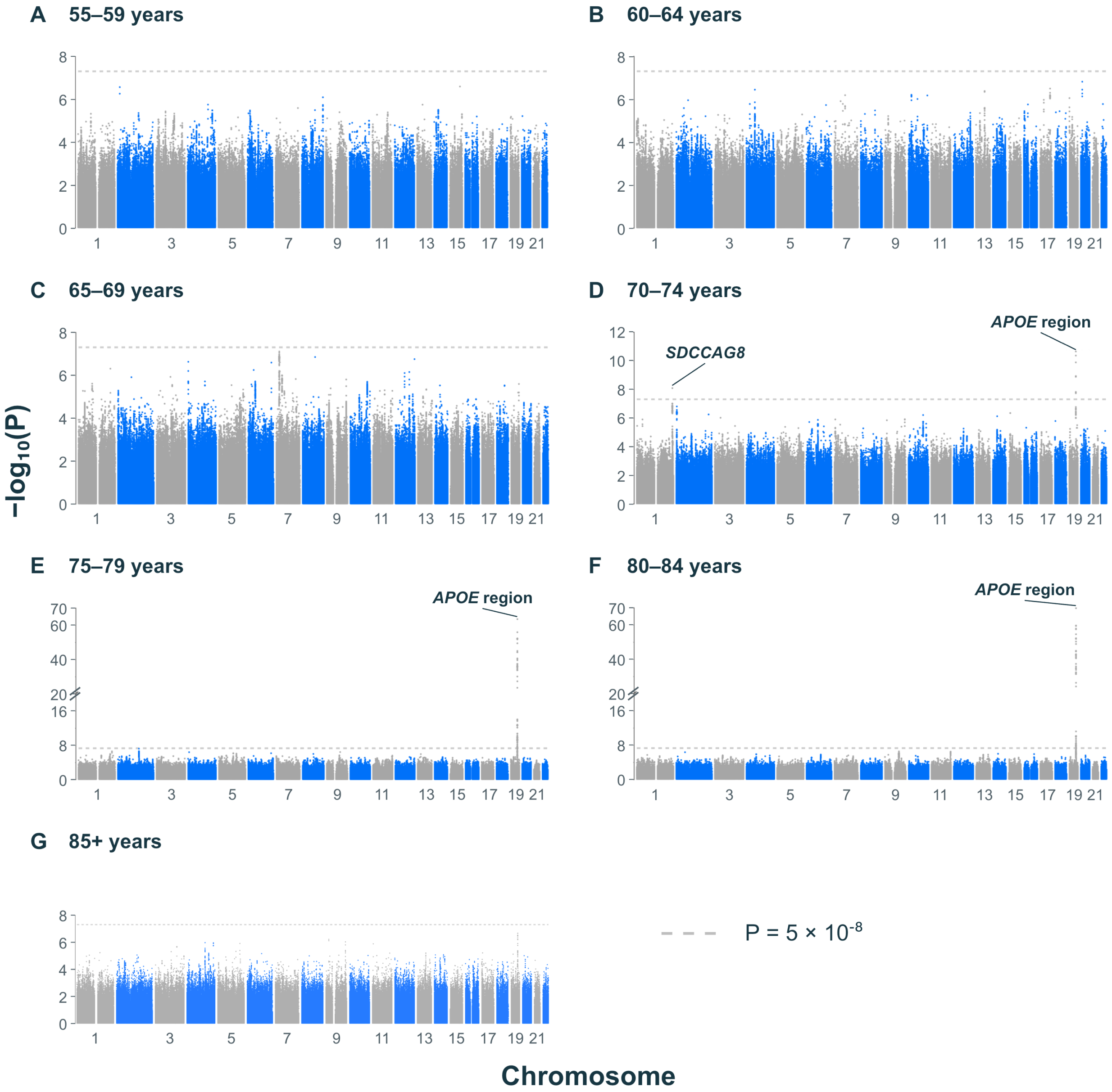



***Supplementary Figure S2. Age-stratified GWAS of recorded Sleep Questionnaire response.***

*A–G show association P values for ages 55–59, 60–64, 65–69, 70–74, 75–79, 80–84 and 85+ years, respectively. Each analysis compared respondents with the remaining UK Biobank participants in that age group (Supplementary Table S8). Age refers to 6 March 2024. Variants are arranged by chromosome and GRCh37 position. The dashed line marks* $P = 5 \times 10^{-8}$*. Gene and region labels are positional annotations and do not establish causal genes. E and F use a compressed upper scale above* $-\log_{10}(P) = 20$*.*

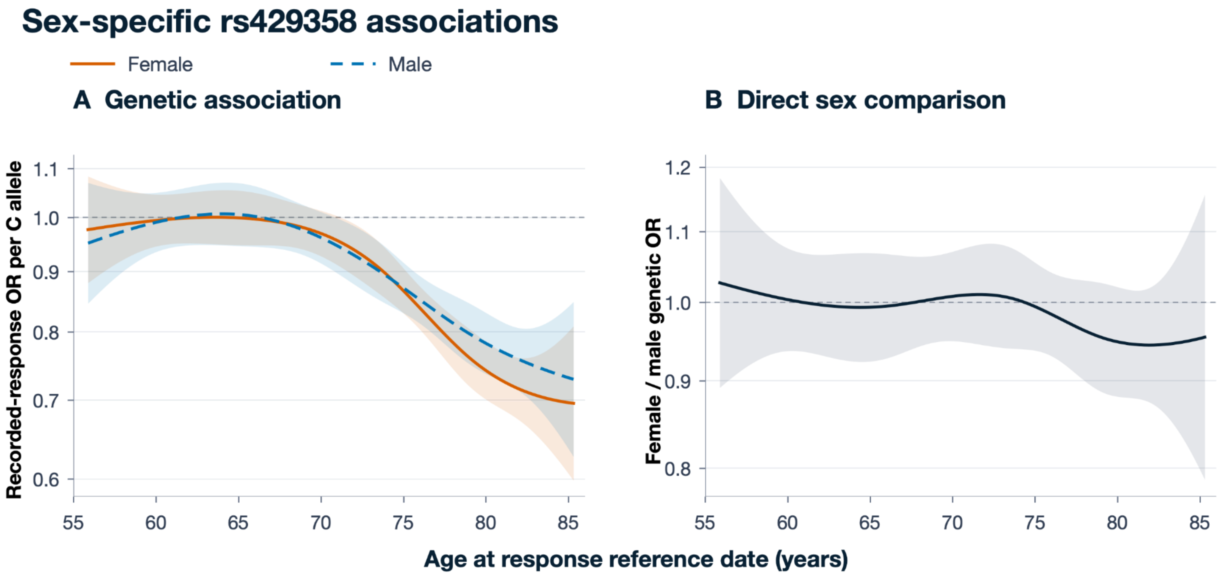


***Supplementary Figure S3. Sex-specific rs429358 associations with questionnaire response.***

*(A) Conditional response odds ratios (ORs) per additional rs429358 C allele in women and men from the primary SX5 model with four spline degrees of freedom. (B) Direct female-to-male ratio of the genetic ORs, calculated using their joint covariance. This ratio does not compare response odds between women and men. The model permits sex-specific baseline and genetic age functions and uses all 458,436 participants. Age at 6 March 2024 entered continuously. Curves span the 1st–99th age percentiles (55.89–85.31 years). Shading shows nominal 95% simultaneous bands from 2,000 joint Gaussian coefficient draws. Panel A shows simultaneous confidence bands for both sex-specific OR curves jointly across the displayed ages, while panel B shows a separate simultaneous confidence band for their ratio. Both vertical axes are logarithmic, with reference lines at 1. The direct-ratio band includes 1 throughout the displayed interval.*

### Supplementary Box 2. Does the stronger rs429358 association at older ages depend on how age is modelled?

The analyses distinguish two relationships.

- **Baseline age function.** How the odds of recorded questionnaire response vary with age among participants with no rs429358 C alleles.
- **Genetic association.** How the odds of recorded response differ per additional rs429358 C allele at a given age, holding other covariates fixed.

An odds ratio (OR) below 1 indicates lower response odds per additional C allele.

| Research question | Models compared | Findings and interpretation |
| --- | --- | --- |
| **Does more flexible age adjustment improve model fit or change the age-constant genetic association?** | **M1, Q2, M2** — linear, quadratic and spline age adjustment, with a constant genetic OR. | The largest absolute difference between observed and fitted response across 12 age–sex groups fell from 12.16 to 4.27 to 2.77 percentage points. The per-allele OR remained approximately 0.89 (**Fig. 5A–C**, **Table S6A**). |
| **Does conventional logistic regression reproduce the GWAS interaction estimate?** | **REGENIE and Q3** — matching quadratic age adjustment and linear genotype-by-age interaction. | In both models, the per-C-allele OR for recorded response was approximately 12% lower at an age ten years older (OR ratios 0.8784 and 0.8782, respectively, **Table S6B**). |
| **Does the interaction persist with more flexible baseline age adjustment?** | **M3, Q3, M4** — linear, quadratic and spline age adjustment, retaining a linear genetic interaction. | The per-allele OR decreased with age under all three specifications. The corresponding ratios of ORs ten years apart were 0.894, 0.878 and 0.877 (**Table S6B**). |
| **What does a single genetic OR across ages conceal?** | **M2, M4, M5** — the same baseline spline specification with constant, linear or nonlinear genetic log ORs. | M5 estimated per-allele ORs of 0.993 at age 60, 0.965 at 70 and 0.760 at 80. The latter corresponds to 24% lower response odds per additional C allele (**Fig. 5C**). |
| **Does the genetic association change at a constant rate with age on the log-odds scale?** | **S4 and S5** — shared linear or nonlinear genetic age functions with separate baseline age curves by sex. | The nonlinear genetic log-OR function fitted better than the linear function (nominal $P = 3.56 \times 10^{-13}$, **Tables S5 and S7**). |
| **Does the age pattern of the genetic association differ between women and men?** | **S5 and SX5** — a shared curve allowing a constant sex difference in log OR, compared with separate curve shapes. | We found little evidence that separate curve shapes improved model fit (nominal $P = 0.442$, **Supplementary Fig. S3** and **Table S5**). |
| **At what age does the genetic log OR decline most steeply?** | **SX5** — alternative spline specifications with 3, 4 and 5 degrees of freedom. | Neither sex met the criteria for a stable age of steepest decline in the genetic log OR. We could not establish which sex reached this point earlier. |

*The supplementary regressions included 458,436 participants. Related participants were retained. P values and confidence bands for the sex-specific models are nominal and assume independent observations. Agreement between REGENIE and Q3 concerns point estimates. The sex-specific comparisons do not establish equivalence between sexes.*

### Supplementary Methods

We asked whether the association between rs429358 in the *APOE* region and recorded UK Biobank Sleep Questionnaire response depended on how we modelled age. We first examined how closely alternative age functions reproduced the observed response percentages. We then allowed the association per additional rs429358 C allele to vary with age and examined whether that pattern differed by sex.

#### Participants and predictor coding

All age-adjustment models included the same 458,436 participants with complete data (248,604 female and 209,832 male). We coded the 174,349 respondents as 1 and the remaining 284,087 participants as 0. We could not establish which of the remaining participants were alive and had an opportunity to respond.

We used each participant’s year and month of birth and assigned the 15th as the day of birth. We calculated age in years by dividing the number of days from that date to 6 March 2024 by 365.25. We modelled age continuously and centred it at the mean age of the 458,936 participants before complete-case exclusions (72.39 years).

We coded genotype as the number of rs429358 C alleles (0, 1 or 2). This single variant does not specify the full *APOE* diplotype. We coded sex as 0 for female and 1 for male participants and genotyping array as 0 for UKBB and 1 for UKBL. We also adjusted for assessment centre (21 indicators for 22 centres, with Barts as reference) and the first 20 genetic principal components.

#### Regression models for recorded response

We fitted conventional logistic regression models separately from the genome-wide association analysis in REGENIE to examine how alternative specifications of age affected the estimated association between rs429358 and questionnaire response.

A direct comparison between the REGENIE interaction model and a model with more flexible age adjustment would involve changes in both the regression procedure and the specification of age. We therefore included a model (Q3) that reproduced the age-related terms of the REGENIE interaction model, comprising linear and quadratic age terms and a linear genotype-by-age interaction.

REGENIE incorporated a leave-one-chromosome-out (LOCO) genetic prediction to account for genome-wide genetic background and relatedness, with approximate Firth correction enabled. The conventional logistic regression models retained related individuals without explicitly accounting for relatedness. The analyses also differed in genotype representation and the derivation of genetic principal components.

For participant $i$, $p_i$ is the probability of a recorded response given the predictors. The M and Q models allowed the intercept to differ by sex and used the same age and genetic functions for both sexes. We estimated the logistic models by maximum likelihood.

#### Compact equation

$$\log(\frac{p_i}{1 - p_i}) = \beta_0 + f(\mathrm{Age}_i) + G_i h(\mathrm{Age}_i) + \beta_{\mathrm{Sex}}\mathrm{Sex}_i + \beta_A A_i + \sum_{k=1}^{21} \gamma_k C_{ik} + \sum_{j=1}^{20} \theta_j \mathrm{PC}_{ij}$$

#### Annotated equation

$$\log(\frac{p_i}{1 - p_i}) = \underbrace{\beta_0}_{\text{intercept}} + \underbrace{f(\mathrm{Age}_i)}_{\substack{\text{centred age (72.39 y)} \\ \mathrm{Age}_i \in \mathbb{R}\ \text{[years]}}} + \underbrace{G_i h(\mathrm{Age}_i)}_{\substack{\text{C-allele association} \\ G_i \in \{0,1,2\}}} + \underbrace{\beta_{\mathrm{Sex}}\mathrm{Sex}_i}_{\substack{\mathrm{Sex}_i \in \{0,1\} \\ \text{ref: Female}}} + \underbrace{\beta_A A_i}_{\substack{\text{array } A_i \in \{0,1\} \\ \text{ref: UKBB}}} + \underbrace{\sum_{k=1}^{21} \gamma_k C_{ik}}_{\substack{\text{centre } C_{ik} \in \{0,1\} \\ \text{ref: Barts}}} + \underbrace{\sum_{j=1}^{20} \theta_j \mathrm{PC}_{ij}}_{\substack{\text{genetic PCs} \\ \mathrm{PC}_{ij} \in \mathrm{R}}}$$

The baseline function $f(\mathrm{Age}_i)$ describes how age contributes to the log odds of response for a participant with zero C alleles. The genetic function $h(\mathrm{Age}_i)$ gives the change in log odds per additional C allele at the same age, sex and other covariate values. The corresponding odds ratio (OR) is

$$\mathrm{OR}_C(\mathrm{Age}_i) = \exp(h(\mathrm{Age}_i))$$

#### Baseline age adjustment and genetic interaction

We varied the baseline age function and the per-allele log OR separately. Each row represents a model fitted to the same participants. We re-estimated every coefficient in each model, including those denoted by the same symbol across rows. Within each model, the coefficients for array, centre and genetic principal components were shared across sexes.

| Model | Baseline age term $f(\mathrm{Age}_i)$ | Per-allele log OR $h(\mathrm{Age}_i)$ | Change in log OR with age |
| --- | --- | --- | --- |
| M1 | $\beta_{\mathrm{Age}}\mathrm{Age}_i$ | $\beta_G$ | Constant across age |
| Q2 | $\beta_{\mathrm{Age}}\mathrm{Age}_i + \beta_{\mathrm{Age}^2}{\mathrm{Age}_i}^2$ | $\beta_G$ | Constant across age |
| M2 | $\sum_{\ell=1}^{4}\delta_\ell B_{i\ell}$ | $\beta_G$ | Constant across age |
| M3 | $\beta_{\mathrm{Age}}\mathrm{Age}_i$ | $\beta_G + \beta_{\mathrm{G,Age}}\mathrm{Age}_i$ | Linear change with age |
| Q3 | $\beta_{\mathrm{Age}}\mathrm{Age}_i + \beta_{\mathrm{Age}^2}{\mathrm{Age}_i}^2$ | $\beta_G + \beta_{\mathrm{G,Age}}\mathrm{Age}_i$ | Linear change with age |
| M4 | $\sum_{\ell=1}^{4}\delta_\ell B_{i\ell}$ | $\beta_G + \beta_{\mathrm{G,Age}}\mathrm{Age}_i$ | Linear change with age |
| M5 | $\sum_{\ell=1}^{4}\delta_\ell B_{i\ell}$ | $\beta_G + \sum_{\ell=1}^{4}\varphi_\ell B_{i\ell}$ | Smooth, potentially nonlinear change |

$B_{i\ell}$ denotes the value of natural cubic spline basis function $\ell$ for participant $i$. The four basis functions are zero at the centring age. In Q3, only the baseline includes a quadratic age term. The genetic log OR remains linear in age. An age-constant OR need not equal the mean of the age-specific ORs.

#### From the genetic term to the per-allele odds ratio

| Models | Per-C-allele odds ratio $\mathrm{OR}_C(\mathrm{Age}_i)$ | Interpretation |
| --- | --- | --- |
| M1, Q2, M2 | $\exp(\beta_G)$ | Each additional C allele multiplies the odds by the same factor at every age. |
| M3, Q3, M4 | $\exp(\beta_G + \beta_{\mathrm{G,Age}}\mathrm{Age}_i)$ | Each additional year multiplies the per-allele OR by $\exp(\beta_{\mathrm{G,Age}})$. |
| M5 | $\exp(\beta_G + \sum_{\ell=1}^{4}\varphi_\ell B_{i\ell})$ | The factor by which the per-allele OR changes each year can vary with age. |

#### Sex-specific extensions

Each S or SX regression included both sexes. With female participants as the reference group, two additional functions describe how the baseline age pattern and the genetic association differ in male participants.

| Component | M and Q models | S and SX models | Meaning of the added function |
| --- | --- | --- | --- |
| Baseline age term | $f(\mathrm{Age}_i)$ | $f(\mathrm{Age}_i) + \mathrm{Sex}_i r(\mathrm{Age}_i)$ | $r(\mathrm{Age}_i)$ is the additional male age term at zero C alleles. |
| Per-allele log OR | $h(\mathrm{Age}_i)$ | $h(\mathrm{Age}_i) + \mathrm{Sex}_i d(\mathrm{Age}_i)$ | $d(\mathrm{Age}_i)$ is the male minus female log OR per allele. |

#### Extended compact equation

$$\log(\frac{p_i}{1 - p_i}) = \beta_0 + f(\mathrm{Age}_i) + \mathrm{Sex}_i r(\mathrm{Age}_i) + G_i\{h(\mathrm{Age}_i) + \mathrm{Sex}_i d(\mathrm{Age}_i)\} + \beta_{\mathrm{Sex}}\mathrm{Sex}_i + \beta_A A_i + \sum_{k=1}^{21} \gamma_k C_{ik} + \sum_{j=1}^{20} \theta_j \mathrm{PC}_{ij}$$

All five models used separate baseline age splines by sex, with $f(\mathrm{Age}_i) = \sum_{\ell=1}^{K} \delta_\ell B_{i\ell}$ and $r(\mathrm{Age}_i) = \sum_{\ell=1}^{K} \rho_\ell B_{i\ell}$. The baseline age function is $f$ for female participants and $f + r$ for male participants. The models differ in their restrictions on the genetic log OR (**Supplementary Table S7**).

#### Sex-specific odds ratios and their direct comparison

$$\mathrm{OR}_{C,\mathrm{Female}}(\mathrm{Age}_i) = \exp(h(\mathrm{Age}_i)) \quad \mathrm{OR}_{C,\mathrm{Male}}(\mathrm{Age}_i) = \exp(h(\mathrm{Age}_i) + d(\mathrm{Age}_i))$$

$$\frac{\mathrm{OR}_{C,\mathrm{Female}}(\mathrm{Age}_i)}{\mathrm{OR}_{C,\mathrm{Male}}(\mathrm{Age}_i)} = \exp(-d(\mathrm{Age}_i))$$

The minus sign arises because $d(\mathrm{Age}_i)$ subtracts the female log OR from the male log OR, whereas the ratio has the female OR in the numerator. A ratio of 1 indicates equal per-allele ORs at that age (**Supplementary Fig. S3B**). In S5 the ratio stays constant even when the absolute difference between the ORs changes with age.

#### Knot selection and spline flexibility

We used four degrees of freedom (df) for the primary natural cubic spline to allow smooth curvature with a limited number of parameters. We pooled both sexes and placed the internal knots at the 25th, 50th and 75th percentiles of age among all 458,436 eligible participants (66.05, 73.72 and 78.98 years). Boundary knots were the youngest and oldest observed ages (53.89 and 89.98 years).

We selected knots using age alone, without reference to response or genotype. Within each spline specification, we used the same knots for baseline and interaction terms in both sexes. We subtracted each basis function’s value at the centring age so that all basis terms were zero at that age. Knot locations describe the age distribution and do not identify biological transitions.

For the five sex-specific models, we kept the same boundaries and placed internal knots at the age tertiles for 3 df (68.89 and 77.22 years) or quintiles for 5 df (64.31, 70.89, 76.05 and 79.98 years). Within each specification, we used likelihood-ratio tests to compare nested models on the same participants and outcomes (**Supplementary Table S5**).

#### Observed response and fitted probabilities

For display only, we grouped participants within each sex by age (<60, 60–64, 65–69, 70–74, 75–79 and ≥80 years). The middle groups included the lower limit and excluded the next cut-off. Observed response was the percentage of the group with a recorded response. Fitted response was the mean of the individual predicted probabilities in that group, expressed as a percentage. Each prediction used the participant’s observed age, genotype and other covariates.

For M1, Q2 and M2, we assessed in-sample fit using the largest absolute difference between observed and fitted response across the 12 groups, in percentage points (**Fig. 5A, B**).

#### Ages used to display the genetic association

We evaluated M4 and M5 at 150 ages (**Fig. 5C, right**) and S5, SX5 and the generalized additive model (GAM) at 201 ages. Both grids spanned the 1st to 99th age percentiles (55.89–85.31 years). All eligible ages contributed to fitting. For M4 and M5, we also evaluated ages 60, 70, 75, 80 and 85 exactly. For S5, SX5 and the GAM, we used the nearest grid age (e.g. 80.01 years for age 80).

#### Uncertainty in the genetic association

The M and Q comparisons provided point estimates only. For the sex-specific analyses, we used 2,000 joint Gaussian draws of the model coefficients (seed 20261121). We calculated the maximum absolute standardized deviation across each set of curves and ages to construct nominal 95% simultaneous bands.

In each model, one band covered the female and male OR curves jointly across all displayed ages. We used the joint coefficient covariance to construct a separate band for their ratio. Derivatives and their direct sex contrasts also had separate bands. We made no adjustment across models or analyses. The tests and bands assumed independent observations.

#### Alternative smoothing model

As a sensitivity analysis in the same sample, we fitted a GAM with separate penalized cubic regression splines by sex for baseline age and the genetic association. We used R[1] 4.6.0 and the bam function in mgcv 1.9-4 with fast restricted maximum likelihood, discrete computation and basis dimension $k = 6$ per smooth[2,3].

We centred the genotype at the sample mean (0.309 C alleles). The genetic smooths included constant and linear components. We calculated contrasts for one additional C allele and used the unconditional Bayesian covariance corrected for smoothing parameter uncertainty[4]. The GAM was excluded from the nested logistic model tests.

##### Exploratory timing of the steepest decline

In SX5, we sought the age of fastest decline in the genetic log OR, $h(\mathrm{Age}_i) + \mathrm{Sex}_i d(\mathrm{Age}_i)$, using central differences at ±0.005 years and checking at ±0.01 years. The minimum slope does not identify biological onset or the fastest decline in response probability.

| Timing criterion | Requirement for reporting a stable age |
| --- | --- |
| **Minimum slope** | The slope had to have a unique minimum $m \leq -0.0001$ log-OR units per year. |
| **Region near the minimum** | Ages with slopes $\leq m + 0.10\lvert m\rvert$ had to form one interval no wider than 10 years and more than one year from each end of the grid. |
| **Across spline fits** | For each sex, all three SX5 fits had to meet both criteria above. The estimated ages had to span at most three years and the three intervals had to overlap. |
| **Coefficient draws** | For each sex, at least 80% of draws in each fit had to meet the first two criteria. |
| **Comparison by sex** | Both sexes had to qualify separately and jointly in ≥80% of draws per fit. The same sex had to reach the minimum first in all three fits to establish an order. |

Quantiles of the timing difference between sexes used only draws in which both sexes qualified. These descriptive summaries cannot be interpreted as unconditional confidence intervals.

#### Supplementary Results

##### Baseline age adjustment and genetic association

The largest absolute difference between fitted and observed response across the 12 groups fell from 12.16 percentage points with linear age to 4.27 with quadratic age and 2.77 with a spline. The corresponding age-constant per-C-allele ORs were similar at 0.893, 0.890 and 0.890 (**Fig. 5A–C**, **Supplementary Table S6A**).

The estimated genotype-by-age interaction was nearly identical between REGENIE and Q3, with annual changes in the per-C-allele log OR of −0.01297 and −0.01299, respectively (**Supplementary Table S6B**). The two point estimates differed by approximately 0.2%.

We examined the sensitivity of the interaction to the specification of baseline age. The annual change in the per-C-allele log OR was −0.01125 with linear age adjustment (M3), −0.01299 with quadratic adjustment (Q3) and −0.01309 with natural cubic spline adjustment (M4). Thus, allowing greater flexibility in the underlying age–response relationship did not attenuate the negative genotype-by-age interaction.

Allowing a nonlinear genotype-by-age interaction in M5 changed the shape of the genetic association despite little change in grouped response predictions. The M5 per-allele OR was 0.993 at age 60, 0.965 at 70 and 0.760 at 80 (**Fig. 5C, right**).

##### Sex-specific models and sensitivity to smoothing

With 4 df, a shared nonlinear curve fitted better than a shared linear slope (S4 to S5, nominal $P = 3.56 \times 10^{-13}$). We found little evidence that separate curves by sex improved fit beyond a constant sex difference in log OR (S5 to SX5, $P = 0.442$). The 3- and 5-df analyses gave similar results (**Supplementary Table S5**).

At approximately 80 years, the primary SX5 per-allele ORs were 0.741 in female and 0.782 in male participants. The female-to-male ratio was 0.948 (nominal 95% simultaneous band at this age, 0.881–1.021). The corresponding GAM per-allele ORs were 0.754 and 0.788. In all three SX5 fits and the GAM, simultaneous bands for the ratio included 1 at all 201 ages. This does not establish equivalence between sexes.

##### Exploratory timing

Neither sex met the criteria for a stable age of fastest decline in the genetic log OR. Across the three SX5 fits, the lowest proportions of draws meeting the within-fit criteria were 48.1% for female participants, 63.8% for male participants and 34.1% jointly, all below the 80% threshold. We could not establish which sex reached the steepest decline earlier.

### Supplementary Table S5. Nested comparisons of genetic age functions

| Comparison | Spline df | Test df | Likelihood-ratio statistic | Nominal P |
| --- | --- | --- | --- | --- |
| S2 → S5 | 4 | 4 | 331.62 | $1.63 \times 10^{-70}$ |
| S4 → S5 | 4 | 3 | 61.02 | $3.56 \times 10^{-13}$ |
| S5 → SX5 | 4 | 4 | 3.74 | 0.442 |
| S2 → SX5 | 4 | 8 | 335.37 | $1.20 \times 10^{-67}$ |
| S4 → SX4 | 4 | 1 | 1.84 | 0.175 |
| SX4 → SX5 | 4 | 6 | 62.93 | $1.14 \times 10^{-11}$ |
| S2 → S5 | 3 | 3 | 330.88 | $2.06 \times 10^{-71}$ |
| S4 → S5 | 3 | 2 | 60.30 | $8.04 \times 10^{-14}$ |
| S5 → SX5 | 3 | 3 | 3.07 | 0.381 |
| S2 → SX5 | 3 | 6 | 333.94 | $4.31 \times 10^{-69}$ |
| S4 → SX4 | 3 | 1 | 1.83 | 0.177 |
| SX4 → SX5 | 3 | 4 | 61.54 | $1.37 \times 10^{-12}$ |
| S2 → S5 | 5 | 5 | 333.17 | $7.35 \times 10^{-70}$ |
| S4 → S5 | 5 | 4 | 62.56 | $8.39 \times 10^{-13}$ |
| S5 → SX5 | 5 | 5 | 3.30 | 0.653 |
| S2 → SX5 | 5 | 10 | 336.47 | $2.95 \times 10^{-66}$ |
| S4 → SX4 | 5 | 1 | 1.84 | 0.175 |
| SX4 → SX5 | 5 | 8 | 64.03 | $7.52 \times 10^{-11}$ |

Spline df specifies the flexibility of each spline (4 primary, 3 and 5 sensitivity). Test df counts the additional parameters in the larger model. All comparisons used the same participants and sex-specific baseline splines. Nominal P values assume independent participants.

S2 → S5 tests for age variation in a shared genetic association, S4 → S5 for nonlinearity and S5 → SX5 for different shapes by sex beyond a constant offset. S2 → SX5 allows age variation separately by sex. S4 → SX4 tests for different linear slopes and SX4 → SX5 for nonlinearity beyond sex-specific linear slopes.

#### Supplementary Table S6. Genetic association estimates under alternative regression procedures and baseline age specifications

##### A. Models assuming an age-constant genetic association

| Model | Baseline age adjustment | Per-C-allele OR |
| --- | --- | --- |
| M1 | Linear | 0.892870 |
| Q2 | Quadratic | 0.890330 |
| M2 | Natural cubic spline (4 df) | 0.890284 |

##### B. Models allowing a linear genotype-by-age interaction

| Model | Baseline age adjustment | Genetic log-OR change per year | OR ratio per decade |
| --- | --- | --- | --- |
| REGENIE | Quadratic | −0.012966 | 0.8784 |
| Q3 | Quadratic | −0.012993 | 0.8782 |
| M3 | Linear | −0.011245 | 0.8936 |
| M4 | Natural cubic spline (4 df) | −0.013095 | 0.8773 |

All estimates are oriented to the rs429358 C allele. We reversed the sign of the T-allele coefficient reported by REGENIE. The comparison concerns point estimates and does not isolate the contribution of relatedness.

The OR ratio per decade is the per-allele response OR at age $a + 10$ divided by that at age $a$, calculated as $\exp(10\beta_{\mathrm{G,Age}})$. Values below 1 indicate a lower per-allele OR at older ages.

#### Supplementary Table S7. Restrictions defining the sex-specific genetic models

| Model | Female log OR $h(\mathrm{Age}_i)$ | Male minus female log OR $d(\mathrm{Age}_i)$ | Genetic association by sex |
| --- | --- | --- | --- |
| S2 | $\beta_G$ | $\beta_{\mathrm{G,Sex}}$ | Separate age-constant ORs |
| S4 | $\beta_G + \beta_{\mathrm{G,Age}} \mathrm{Age}_i$ | $\beta_{\mathrm{G,Sex}}$ | Shared linear slope |
| SX4 | $\beta_G + \beta_{\mathrm{G,Age}} \mathrm{Age}_i$ | $\beta_{\mathrm{G,Sex}} + \beta_{\mathrm{G,Sex,Age}} \mathrm{Age}_i$ | Sex-specific linear slopes |
| S5 | $\beta_G + \sum_{\ell=1}^{K} \varphi_\ell B_{i\ell}$ | $\beta_{\mathrm{G,Sex}}$ | Shared spline shape |
| SX5 | $\beta_G + \sum_{\ell=1}^{K} \varphi_\ell B_{i\ell}$ | $\beta_{\mathrm{G,Sex}} + \sum_{\ell=1}^{K} \psi_\ell B_{i\ell}$ | Sex-specific spline shapes |

The primary natural cubic spline used $K = 4$ degrees of freedom. We repeated the five fits with $K = 3$ and $K = 5$. A constant $d(\mathrm{Age}_i)$ allows the two log ORs to differ by a fixed amount. Only SX4 and SX5 allow that difference to change with age.

**Supplementary Table S8. Sample sizes in the age-stratified UK Biobank GWASs**

| Discovery age group | Final association N | Respondents | Remaining participants |
| --- | --- | --- | --- |
| 55–59 | 46,994 | 16,833 | 30,161 |
| 60–64 | 63,247 | 25,094 | 38,153 |
| 65–69 | 73,969 | 32,292 | 41,677 |
| 70–74 | 88,358 | 37,815 | 50,543 |
| 75–79 | 118,530 | 40,965 | 77,565 |
| 80–84 | 86,285 | 19,644 | 66,641 |
| ≥85 | 7,289 | 1,048 | 6,241 |

*Age was calculated on 6 March 2024. The seven analyses included 173,691 respondents and 310,981 remaining participants in total. The primary pooled GWAS (**Fig. 1**) included 174,487 respondents and 284,139 remaining participants.*
